# Minimum dietary diversity and its associated factors among pregnant women of Lamjung district, Nepal

**DOI:** 10.64898/2026.12.02.26369544

**Authors:** Sapana Thapa, Ashok Bhurtyal

**Affiliations:** Central Department of Public Health, Institute of Medicine, Tribhuvan University, Kathmandu, Nepal

## Abstract

**Introduction:** Proper nutrition is vital for the health and development of both mother and baby, with long-lasting impacts on overall well-being. During critical growth stages, such as pregnancy, ensuring adequate nutrition is paramount. A diverse diet, encompassing a variety of foods from different food groups, is crucial to meeting the nutritional needs of both the mother and the developing fetus. Dietary diversity serves as a measure of nutrient adequacy and dietary quality, playing a significant role in promoting physical and mental health during pregnancy

**Method and Material:** A cross-sectional study was conducted to explore factors associated with minimum dietary diversity among pregnant women in Besishahar, Dordi, and Sundarbazar municipalities of Lamjung district. Using simple random sampling, 330 pregnant women were selected from the antenatal register of government health facilities and help of FCHVs. Face-to-face interviews were conducted using a validated tool for Minimum Dietary Diversity for Women (MDDW). Ethical approval was obtained from the Institutional Review Board (IRB) of the Institute of Medicine, and written consent and assent were obtained from participants and their guardians. Data were collected, entered into EpiData, and analyzed using SPSS version 26.

**Results:** The majority of participants, comprising 64.2%, displayed adequate dietary diversity, indicating a varied consumption of food groups. Commonly consumed foods included grains, tubers, and pulses, with pulses being widely prevalent among 91.8% of participants. However, nuts, seeds, and vitamin A-rich fruits and vegetables were less commonly eaten, reported only by 18.2% and 9.7% of participants, respectively. Higher education level and occupation, as well as economic status, demonstrated significant associations with dietary diversity (p-value < 0.05). individuals with more than secondary education had significantly higher odds (cOR=2.937, 95% CI: 1.844-4.678) of achieving dietary diversity compared to those with lower education levels. Similarly, individuals with cash earnings exhibited twice higher odds (cOR=2.321, 95% CI: 1.302-4.139) of consuming a diverse diet compared to non-earning individuals. Furthermore, pregnancy trimester, antenatal care (ANC) visits, vitamin intake, nutrition knowledge, women’s empowerment, and household food insecurity were also significantly associated with dietary diversity (p-value < 0.05) in bivariate analysis. The likelihood of consuming a diverse diet was twice as high among women with education beyond secondary level compared to those with education below secondary level (aOR = 2.09, 95% CI: 1.14-3.85). Similarly, the probability of having a diverse diet was nearly five times greater among women earning an income compared to those without any income (aOR= 4.67, 95% CI: 1.09-20.1). Women from wealthier households were 3.3 times more likely to consume a diverse diet than those from lower-income households (aOR=3.31, 95% CI: (1.297-8.48). Women who indicated multivitamin usage were twice as likely to consume a varied diet compared to those who did not report using multivitamins (aOR= 2.035, 95% CI: (1.06-3.99).

**Conclusion:** Promoting adequate minimum dietary diversity among pregnant women requires comprehensive approach which addresses various socio-economic and healthcare determinants. Enhancing educational opportunities, improving access to healthcare services, promoting women’s empowerment, and addressing household food insecurity are crucial steps in ensuring optimal maternal nutrition and health outcomes during pregnancy.

## 1 Introduction

Pregnancy is a life stage where various anatomical and physiological changes occur in order to meet escalated metabolic needs for mother and developing fetus (1). This risk is particularly pronounced for girls, who are continuously experiencing psychological, social and physical changes while carrying a child (2). The World Health Organization emphasizes that ensuring sufficient maternal intake of macro and micronutrients is crucial for giving babies the best start in life. (3). During pregnancy proper nutrition is indispensable factors for development as well as durable health outcome of mother and baby (4),(5). The nutritional condition of the mother prior and during pregnancy significantly influence transfer of nutrients to the fetus. This is pivotal in the development of the fetus, decreasing the likelihood of low birth weight, boosting immune function to reduce infection rates, and ultimately enhancing birth results (6), (7).

Malnutrition and food insecurity persist as global issues, particularly prevalent in developing nations, where they disproportionately impact women of childbearing age. (8). Women are more susceptible to experiencing complications throughout pregnancy, childbirth, and unsafe abortion procedures. Additionally, they may encounter social repercussions such as limited empowerment and an increased likelihood of remaining in poverty. Moreover, the nutritional demands of pregnancy are compounded by the fact that women and fetus are growing and maturing. Thus, sufficient nutrition is essential during this crucial period of growth and development, as it is pivotal in establishing a strong biological foundation for the current and future health, well-being, and productivity of women (9). The widespread occurrence and public health impact of micronutrient deficiencies during pregnancy make them a global health priority. (10). Therefore, to address malnutrition and enhance the long-term health outcomes for both mothers and fetuses, the Sustainable Development Goals (SDGs) aim to eliminate all types of malnutrition and foster well-being across all age groups.(11). Therefore, it’s crucial for pregnant mothers and the developing fetus to consume a varied diet meeting minimum nutritional requirement. Minimum dietary diversity involves consumption of a range of foods from different food groups to ensure adequate intake of essential nutrients that support physical and mental health. Meeting this criterion entails consuming five or more out of the ten designated food groups (12) (13). It is increasingly utilized as an indicator for assessing the sufficiency of nutrients and the overall quality of the diet among pregnant women (10).

Pregnant women face a high burden of insufficient dietary diversity due to the monotony of their diets, which primarily consist of cereal-based foods (14). Inadequate food diversity and poor nutrition contribute to 7% of the global disease burden and one-fifth of maternal deaths and adverse maternal outcomes (15) (16). In addition, the increasing prevalence of maternal anemia, mortality, and negative birth outcomes is connected to neonatal deaths, which amount to one million fatalities within the initial day and week of life (17). Moreover, 45% of mortality among child of under 5 years old are attributed to undernutrition, with the majority occurring in low and middle-income nations (18). Worldwide, approximately 149.2 million children under the age of 5 are affected by stunted growth, while 45.4 million suffer from wasting (19). Poor nutrition has leads to 99% of maternal death in developing countries globally (8). Anemia in pregnancy threatens 32 million women around the world along with 56% of pregnant women affected in developing countries alone(20). Average number of stunted children is declining in all regions except Africa and 75% of all children suffering from severe wasting in Asia (19). In South Asia and sub-Saharan Africa, there is a notably high prevalence of micronutrient deficiencies, particularly in calcium, zinc, iodine, and vitamin B12 (21). Likewise, there is a growing trend of nutritional deficiencies among women of reproductive age in Nepal. (22) (23).

In Nepal, practice of early marriage and child bearing is very common since early days. According to NDHS 2022, median age of first marriage is 17.9 years among the women and 27.1% of the adolescent girls are married (24). Nepal rank second highest adolescent fertility rate among Southeast Asian countries after Bangladesh (81 per 1,000). Despite of all this all, diet is the major component to achieve the optimum health of pregnant mother as well as babies. The Nepal National Micronutrient Status Survey (NMSS) 2016 documented the dietary patterns of women in their reproductive years(22). The survey revealed that 46% of women aged 15-49 had a diverse diet. In addition, micronutrient deficiency in Nepal varies from 6.2% to 59% for different type of micronutrients because all Nepalese are not privileged to consume diverse diet (23). As per the Nepal Demographic Health Survey 2016, while the prevalence of anemia among women has risen, there has been a slight decrease in anemia among pregnant women (25). In 2022, the neonatal mortality rate remained stagnant at 21 deaths per 1000 live births compared to 2016, with maternal anemia identified as a contributing factor(26). Zinc deficiency in mother during prenatal and postnatal period is detrimental for mother as well as baby which account about 61% in pregnant women(27). Additional evidence has shown that, from 2017 and 2019 individual dietary diversity score of mothers has increased from 4.1 to 4.4 and percentage of minimum dietary diversity of the mothers has also increased from 36% to 45 % (28).

Maternal malnutrition remains a major public health concern in Nepal, particularly in rural communities where achieving minimum dietary diversity among pregnant women is challenging. Despite national surveys and nutrition programs, limited evidence exists regarding dietary diversity and its associated factors among pregnant women, especially in the hilly regions of Nepal. Most existing studies have focused on women of reproductive age or populations in the Terai region, leaving important gaps in understanding the context-specific factors influencing dietary diversity during pregnancy. Identifying these factors is essential for developing targeted, evidence-based nutritional interventions.

Nepal has implemented several initiatives, including the Scaling Up Nutrition (SUN) Movement and Multisector Nutrition Plans, to improve maternal and child nutrition(29). However, context-specific evidence is needed to strengthen these interventions and address inadequate dietary diversity during pregnancy. This study aimed to assess minimum dietary diversity and its associated factors among pregnant women in rural Nepal, providing evidence to inform nutrition policies, guide program planning, and support interventions aimed at improving maternal and fetal health

To ensure the effectiveness of nutritional programs, minimum dietary diversity was recognized as critical factor that could not be ignored. In pregnant women low dietary diversity observed was attributed to various factors. My study aimed to address this knowledge gap by examining the factors linked with minimum dietary diversity and assessing whether there is evidence suggestive of nutritional programs in Nepal. From a policy perspective, the timely generation to such evidence could inform policymakers on how to design effective strategies to increase minimum dietary diversity Furthermore, it was crucial for program planners, healthcare professionals, and stakeholders engaged in tackling this sensitive matter

### Age

A community based cohort from India reveled that mother under the age of 20 (<20) years had 5 fold greater odds of having low minimum dietary diversity and to the mother aged 24 years and above (30). Study taken place in southern Ethiopia to investigate the determinant of pregnant women dietary diversity was found a significant associated between age and dietary diversity in the research area (31). In contrast, study conducted by Linda A. Gyimah in Ghana showed that the age had no any differences in the pregnant women minimum dietary diversity (32).

### Family type

Community-based cross-sectional study in Nepal found that family type was significant associated with higher likelihood of having varied diet. Pregnant women from joint/extended families were 2.7 times more likely to have a varied diet compared to those from nuclear families. (33). similarly, A study in Pune, India also identified a notable link between family size and minimum dietary diversity. The study showed that mothers living in joint families were 0.3 times less likely to meet the minimum dietary diversity standards than mothers in nuclear families. (30).

### Educational status of mother

A research conducted in India regarding “dietary diversity and its association with anemia among women of reproductive age” discovered that women with increased levels of education were more likely to consume a wider variety of foods. (34). A comparable result was discovered in a cross-sectional study carried in Nepal (33). Additionally, a study conducted in Ghana also revealed a directional relationship between maternal qualification and the minimum dietary diversity of women(35).

### Household head

The existing literature does not indicate a connection between household headship and minimum dietary diversity. Nevertheless, it could be a significant factor influencing dietary diversity, and thus, it has been incorporated into the study.

### Employment status

Several studies have attempted to study the relationship between employment status and dietary diversity. For instance, a study performed in southern Ethiopia showed a significant correlation between women’s employment status as an employee and minimum dietary diversity (36). Similarly, study conducted in Nepal demonstrated that employed expected mother were twice as likely to consume a diverse food group in comparison to unemployed pregnant women(33). Likewise, facility-based study from Kenya found that employed women who engaged in farming had increased chance of meeting MDD (37).

### Husband’s education and occupation

A study carried out in southern central Ethiopia reveled that the husband’s occupation and level of education attainment were linked with dietary diversity (38). A comparable result was also noted in a study conducted in Nepal (33).

### Wealth status

Numerous studies have attempted to investigate the correlation between socioeconomic status and food security. Studies from various countries including Bangladesh, Vietnam, and Ethiopia have shown a directional relation between maternal minimum dietary diversity and socioeconomic class (39). Similarly, studies from Bangladesh (40), Ghana (41) and Kenya (37) revealed that Women from more affluent households demonstrated a higher inclined to consume a varied diet in contrast to those from less affluent households..

### Knowledge on appropriate nutrition

A study conducted in Bangladesh to assess the effectiveness of the MNCH program in specific areas revealed that there was a significant correlation between maternal knowledge of proper diet and maternal dietary diversity(42). Similarly, a study conducted in Uttar Pradesh, India found a significant correlation between dietary diversity and maternal knowledge, with women who possessed a high level of knowledge on dietary diversity having 2.2 times greater odds of achieving dietary diversity than those with low knowledge(43).

### Maternal health

Despite multiple attempts to explore the connection between maternal health factors such as parity, ANC checkups, and the number and timing of these checkups in relation to dietary diversity, only a few studies have studied the effect of maternal health on dietary diversity intake. A study conducted in health facilities in Ghana found no significant association between parity and dietary diversity (32).

### Household hunger

In Ghana, a study indicated that the household hunger scale, lived and eating habits of adolescent mothers did not differ significantly based on minimum dietary diversity. Nevertheless, a greater percentage of participants from low and moderate lived poverty index and severe hunger category were found to have inadequate dietary diversity. (32).

### Women empowerment

The Ghana Demographic Health Survey indicated that women who participate in household purchasing decisions are more likely to attain dietary diversity than those who do not have a voice in such matters (44). Additionally, research conducted in northern Benin discovered a positive association between women’s participation in household decision-making and meeting minimum dietary diversity standards (45). Likewise, research conducted in Nepal indicated that women who manage their own income typically exhibit improved maternal dietary diversity (46). This discovery aligns with the results of a study conducted in Ghana by Ross et al. (47).

### Food taboos

A study carried out in western Nepal revealed no correlation between dietary intake among mothers who adhered to food taboos and those who did not (33). The same conclusion was drawn from the study conducted in China. (48).

### Nutritional status

In the current study, Mid Upper Arm Circumference (MUAC) was employed as an indicator of body weight to assess the nutritional status of women, as it remains unaffected by gestational age and is commonly utilized as a measure of fat-free mass (49). No link was found between minimum dietary diversity and underweight among gestating (35). Similar kind of finding has been shown by the study done in Rwanda (50). However, there could be association between MDD and maternal weight (MUAC).

### Study Design, Setting, and Population

A quantitative, descriptive cross-sectional study was conducted among pregnant women residing in Besishahar, Sundarbazar, and Dordi municipalities of Lamjung district, Nepal. The sampling frame was developed using antenatal care (ANC) registers (HMIS 3.6) maintained at health facilities and information provided by Female Community Health Volunteers (FCHVs) in the respective wards. Lamjung district, located in the hilly region of Nepal, covers an area of 1,692 km² and comprises four municipalities and four rural municipalities. According to the 2021 National Population and Housing Census, the district had a total population of 155,852, including 41,726 women of reproductive age. The district was purposively selected because of the implementation of nutrition initiatives, including the Multisector Nutrition Plan (MSNP), Suaahara program, and community-based nutrition interventions supported by the Rural Community Development Center and World Vision International Nepal. Despite these initiatives, evidence regarding minimum dietary diversity and its associated factors among pregnant women in the district remains limited. The study therefore aimed to address this evidence gap and generate findings to inform context-specific maternal nutrition interventions.

### Sampling method and Sample size

Dordi, Besishahar, and Sundarbazar municipalities of Lamjung district were chosen as the study areas for assessing out outcome variable. The list of gestating females for the selected study sites was obtained from the ANC register 3.6 at health posts and through FCHVs. Also, Female Community Health Volunteers (FCHVs) were utilized to track pregnant women, establishing the sampling frame. Pregnant women were chosen randomly through lottery method from the available sampling frame

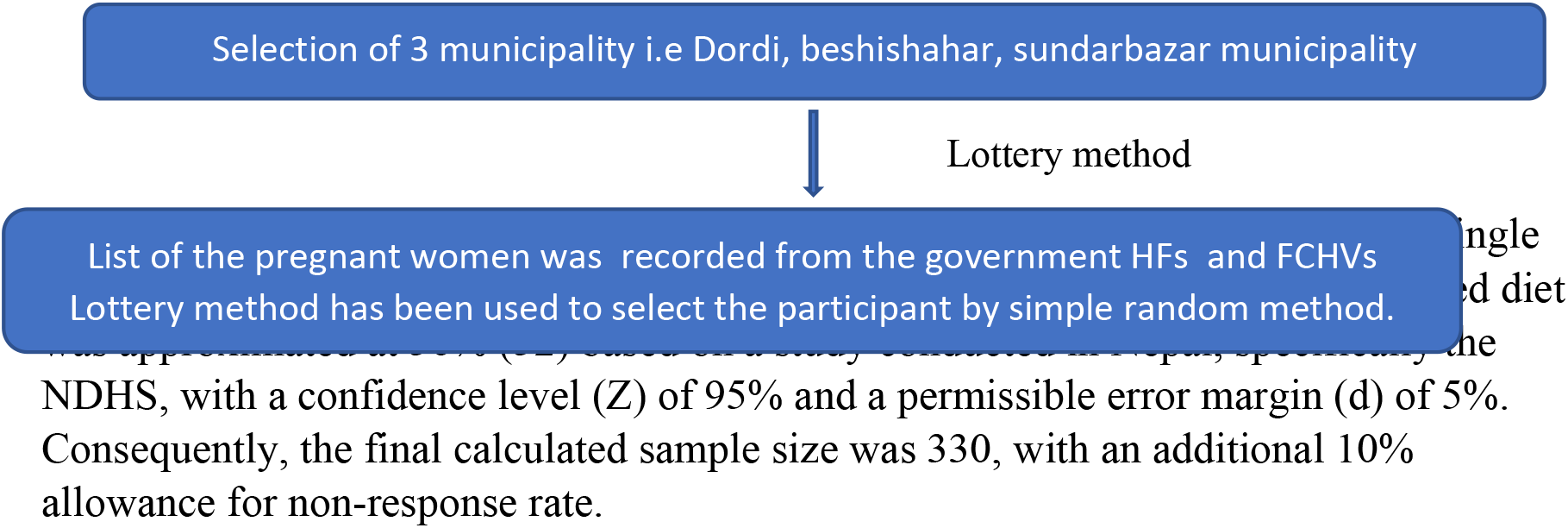

The required sample size for data collection was determined using the following single Proportion formula (51). The proportion (p) of pregnant women consuming a varied diet was approximated at 56% (52) based on a study conducted in Nepal, specifically the NDHS, with a confidence level (Z) of 95% and a permissible error margin (d) of 5%. Consequently, the final calculated sample size was 330, with an additional 10% allowance for non-response rate.

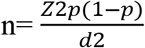

Where n is the needed sample size

Z (95% confidence interval) = 1.96

p (55% expected prevalence) = 0.56

q (5% allowable error) = 0.05

So, substituting these values into the formula (n = 1.96^2^*0.56(1-0.54)/0.05^2^ = 379

Expected pregnancies for the year 2080/81 for selected site Dordi (302), Besishahar (671) and Sundarbazar (461) municipalities =1434

Keeping the finite population size sample size calculated to be 300

Including 10% non-response rate, final sample size was calculated 330.

The study included pregnant women of reproductive age (15–49 years) who had been residing in Lamjung District for at least one year and were willing to participate voluntarily. Pregnant women with physical or intellectual disabilities that could interfere with participation, those following special diets, those who conceived through in vitro fertilization (IVF), and those in their first trimester (up to 12 weeks of gestation) were excluded from the study. The study was conducted over eight months, from August to March, with data collection taking place between 7 January and 9 February. Data were collected primarily through face-to-face interviews with eligible pregnant women during household visits. The researcher was directly involved in the data collection process, with assistance from one trained field enumerator. Before data collection began, the enumerator received a one-day orientation covering the study objectives, data collection methods and procedures, questionnaire structure, ethical considerations, and effective communication techniques. The researcher closely supervised the enumerator throughout the data collection period to ensure the accuracy, consistency, and overall quality of the collected data.

### Data collection instrument

A structured questionnaire was prepared following dietary diversity related articles and tools that were pertinent to the study objectives and were modified to suit Nepalese context (33),(32). The instruments employed for gauging dietary diversity were modified from the Food and Agriculture Organization’s (FAO) recommendations for evaluating minimum dietary diversity in women. To evaluate dietary diversity, participants were requested to enumerate all the food items they had consumed within the 24 hours preceding the survey. A set of ten food groups was employed, with individuals who consumed fewer than five food groups classified as having insufficient dietary diversity, while those who consumed five or more food groups were regarded as practicing adequate dietary diversity(13).

A validated equity tool 2016 questionnaire measure was adapted for measuring wealth index (53). Food and Nutrition Technical Assistance (FANTA) project has develop the guideline for assessing the household food insecurity. It consists of nine question representing access and frequency of occurrence of food insecurity over the past 4 weeks (54). In order to access the appropriate knowledge of nutrition among the respondent, questionnaire was developed following knowledge attitude and practice manual guideline by FAO (55). Moreover, a research conducted in Ethiopia regarding nutritional knowledge in expecting women was adopted for which single correct answer was given a score 1. Knowledge score of pregnant women 6 and above were considered as adequate knowledge and <6 were considered inadequate knowledge (56).

The prevalence of hunger in the household was investigated by using Household Hunger Scale (HHS). Household hunger scale consists of 3 questions i.e. no access to the food because of inadequate resources, household member went to bed hungry in night and household member went hungry a whole day and night and how often for each question. Scores range from 0 to 6, with scores of 4 to 6 indicating severe hunger, scores of 2 to 3 indicating moderate hunger, and scores below 2 indicating little or no hunger (57). Lastly, the women empowerment index was computed based on two sources: Nepal’s DHS(58) and women’s empowerment and health outcome (54). This index has used five indicators i.e. woman’s involvement in engagement in decision-making at household, involved in community groups, money earnings, property/land authority, and qualification. The women’s empowerment index (WEI) ranged from 0 to 7. Women who scored 0, 1, or 2 on the index were classified as having low levels of empowerment. Women who received a total score of 3 or 4 were categorized as moderately empowered, while women with scores of 5, 6, or 7 were considered highly empowered.

Mid Upper Arm Circumference (MUAC) was utilized as an indicator for body weight to assess the nutritional status of women. This is because MUAC serves as a reliable measure of fat-free mass and is not influenced by gestational age. (49). MUAC measurements were taken using a non-stretchable MUAC tape supplied by UNICEF. Values below 23 were categorized as undernourishment, while values above 23 were considered as normal MUAC. Currently, there are no universally accepted MUAC cut-off points.(35).

### Methods of data management and analysis

The researcher conducted data compilation, verification, editing, and coding to ensure data quality. Questionnaire responses were systematically coded and inputted into Epidata Entry 3.0. Subsequently, the data was exported to IBM SPSS Version 26 for consistency checks, cleaning, and editing. All statistical analyses were conducted using IBM SPSS.

Descriptive analysis was performed to summarize the data as per the study variables. Univariate analysis by frequency table was done for descriptive purpose. to examine the relationship between the various independent variables and adequacy of minimum dietary diversity bivariate analysis was done; Chi-square test was applied to test the association between dependent variable and selected explanatory variables. Odds ratio was determined at 95percent CI. Variable which have p value less than 0.25 in bivariate analysis was analyzed by multivariate logistic regression. For the collinearity of the data VIF test was done, where no collinearity was observed among any of the independent variable as all the set of variables had VIF less than 5, i.e. highest VIF reported was 2.0.

### Validity and reliability

In order to increase content and face validity, questionnaire was finalized through appraisal and verification by the supervisor and suggestions from expert of nutrition. Validated tool has been used for the collection of information like MDD, household food insecurity scale, Household Hunger Index, Empowerment Index, Knowledge on nutrition by the pregnant women. Contextualization of the tool was done by review of national documents and consultation with the supervisors as well as experts. Reliability of the tool was established by pre-testing it in 10% non-sampled municipality i.e. Marshyandi municipality and further modification of tool was done. Cronbach’s alpha was calculated to ascertain internal consistency using IBM SPSS which was found to be 0.81. Tool was translated in Nepali language for administration and back translated into English with the help of experts and supervisor.

### Supervision and monitoring

Researcher herself was involved in data collection along with field enumerator. Field enumerator was supervised every day. Enumerator have checked the completeness of data at the end of the day. Researcher checked 20% of the total data collected randomly at the end of the day.

### Ethical consideration

Ethical clearance was attained from Institutional Review Board of IOM. Information and consent forms then prepared in Nepali language. Written consent was obtained from the respondent guardian’s and ascent was taken from the respondents by explaining the purpose of study before questioner administration. All the information collected was confidential and no name was published in the result. After data collection, information regarding Dietary diversity during the pregnancy was explained to research participant

### Limitation of the study

Cross-sectional nature of data in this research poses limitations on its ability to establish causality. Study captured data at point in time, making difficult to determine whether dietary diversity directly influences certain variables or vice versa. Furthermore, the method used to measure dietary diversity, following FAO guidelines, relies on a 24-hour dietary recall. This approach may not fully capture individuals’ typical eating habits or long-term dietary patterns. People’s diets can vary from day to day based on factors like food availability, cultural practices, and personal preferences. Moreover, seasonal variations in food availability can affect dietary intake, particularly in agricultural communities like those in Lamjung District. During lean seasons, when food may be scarce, people may have inadequate reach to diverse diet, impacting their minimum dietary diversity scores. Conversely, during bumper seasons, when food is abundant, individuals may have greater access to a variety of foods, leading to higher diversity scores.

Next limitation of the minimum dietary diversity developed by FAO is its inability to adequately capture the dietary pattern of women who adhere to vegan lifestyle. This study has not captured the dietary choice of individual who abstain from animal product like meat. So, the result may have been underestimated leading to a gap in understanding their nutritional need and potential health outcome.

Another limitation relates to the sampling frame, which was developed in collaboration with Female Community Health Volunteers (FCHVs) and Antenatal Care (ANC) registers. While efforts were made to include pregnant women from these registers, there may be biases if certain women were excluded or not registered, affecting the representativeness of the sample. This could limit the generalizability of the study’s findings to the broader population of pregnant women in Lamjung District. Despite these limitations, the study provides valuable insights into the factors influencing dietary diversity among pregnant adolescents in Nepal. By shedding light on these determinants, the study contributes to the existing knowledge base and highlights areas for further research and public health interventions.

## FINDINGS

### 1.1 Socio-economic Characteristics of the study population

Table 1 provides a summary of the descriptive characteristics of the participant. The mean age of study participant was 26.09 years. The majority of the participant (57.6%) were 26 years of age or younger. The sample was ethnically diverse, with the largest group being Janajati (46.1%), followed by Brahmin/Chhetri (31.5%), Dalit (18.5%), and Others (3.9%). Nearly three fourth of the participant (73.6%) were identified as Hindu, while 18.2% identified as Buddhist, 18 % were Christian and 2.7 % were Islam. Regarding the educations almost all of the participant (98.2%) had attended school. Of those who had attended school the largest proportion, constituting 43.5% had completed education up to the higher secondary level. Additionally, 30.2% had completed the basic level and 9.6 % had attained undergraduate degree. Moreover only, 2.8% boasted postgraduate qualification or higher. The majority of husband, constituting 43.9% have completed basic level education and 31.8% have completed education up to the higher secondary level. Additionally, 11.3% have attained undergraduate degrees and small fraction accounting for 3.9% have postgraduate qualification or higher. However, it is noteworthy that minority of husband, comprising 9.1% have educational attainment below the basic level. The most common occupation for participants was housewife (46.1%), followed by agriculture (20.6%), service (20.3%), business (8.2%), and others (4.8%). Beside that the most common occupation for participants’ husbands was service (35.2%), followed by foreign employment (34.2%), agriculture (10%), business (12.1%), labor work (7.6%), and others (0.9%). More than half of the participants (54.2%) were not paid for their work. Of those who were paid, 28.5% received cash only, 10% received in-kind payments only, and 7.3% received both cash and in-kind payments. In the two third of households (70.6%), the Male was the head of the household.

**Table 1:**
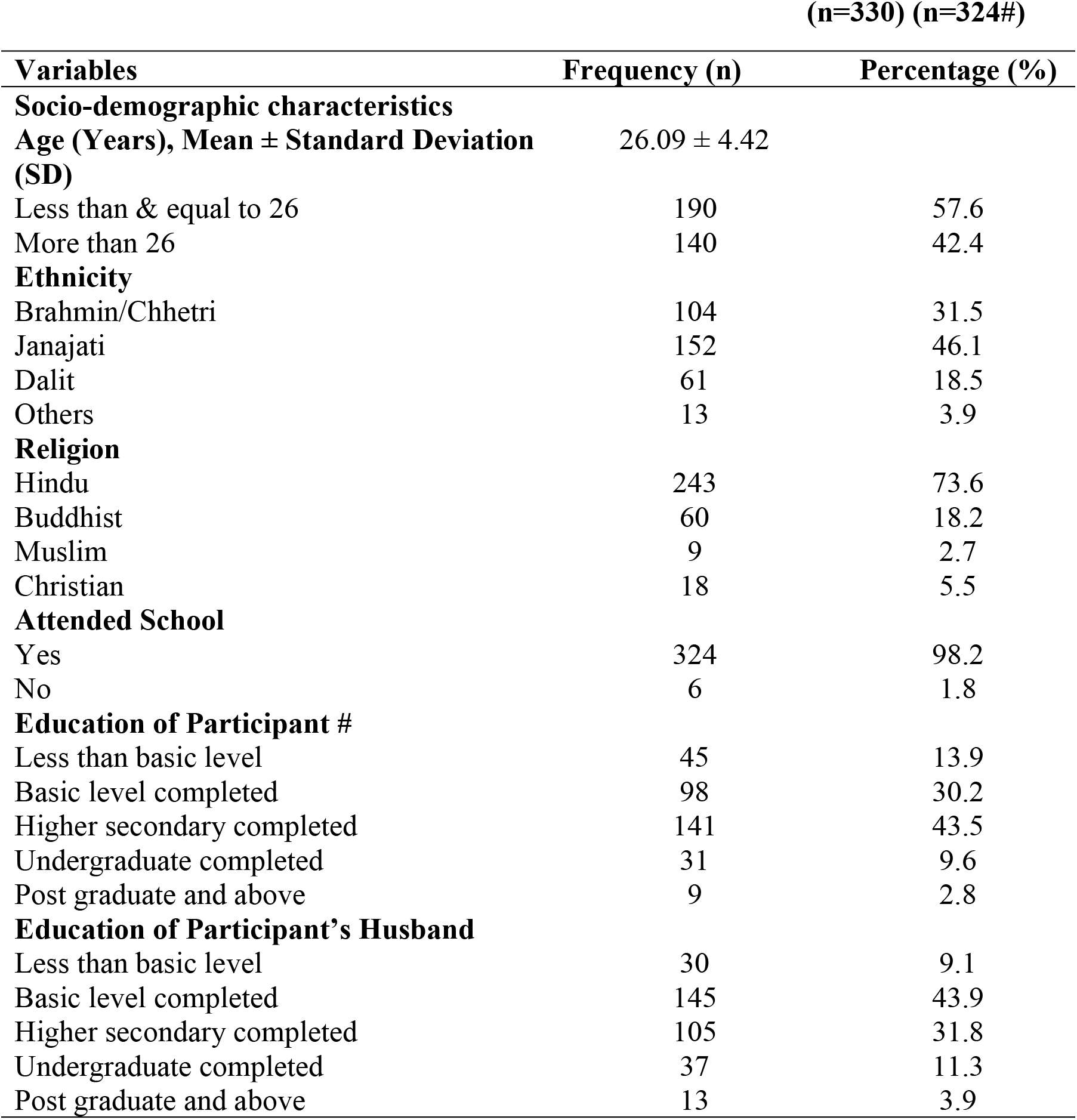
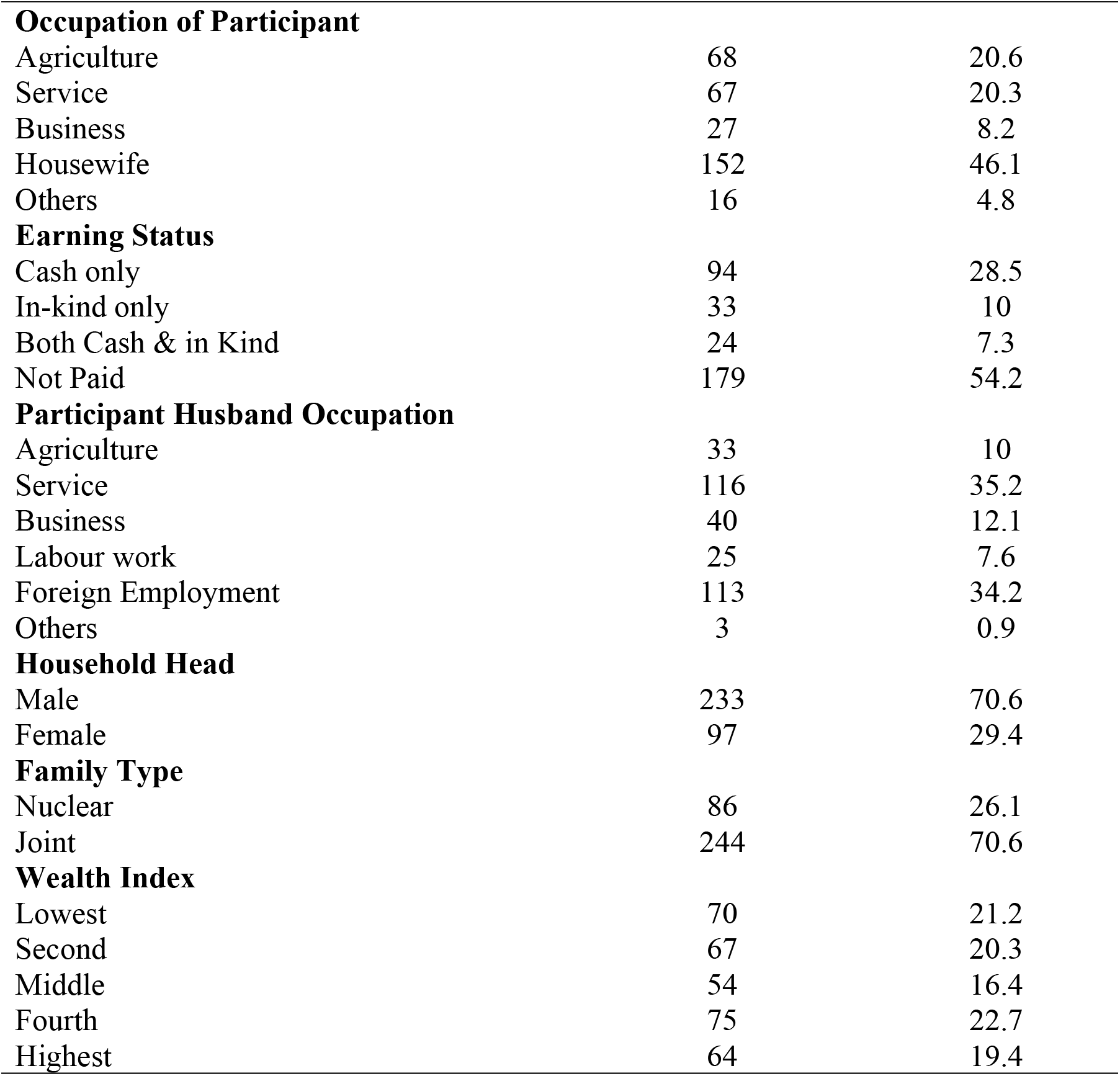
Sociodemographic and socioeconomic characteristics.

| **Variables** | **Frequency (n)** | **Percentage (%)** |
|---|---|---|
| **Socio-demographic characteristics** |  |  |
| **Age (Years), Mean ± Standard Deviation (SD)** | 26.09 ± 4.42 |  |
| Less than & equal to 26 | 190 | 57.6 |
| More than 26 | 140 | 42.4 |
| **Ethnicity** |  |  |
| Brahmin/Chhetri | 104 | 31.5 |
| Janajati | 152 | 46.1 |
| Dalit | 61 | 18.5 |
| Others | 13 | 3.9 |
| **Religion** |  |  |
| Hindu | 243 | 73.6 |
| Buddhist | 60 | 18.2 |
| Muslim | 9 | 2.7 |
| Christian | 18 | 5.5 |
| **Attended School** |  |  |
| Yes | 324 | 98.2 |
| No | 6 | 1.8 |
| **Education of Participant #** |  |  |
| Less than basic level | 45 | 13.9 |
| Basic level completed | 98 | 30.2 |
| Higher secondary completed | 141 | 43.5 |
| Undergraduate completed | 31 | 9.6 |
| Post graduate and above | 9 | 2.8 |
| **Education of Participant’s Husband** |  |  |
| Less than basic level | 30 | 9.1 |
| Basic level completed | 145 | 43.9 |
| Higher secondary completed | 105 | 31.8 |
| Undergraduate completed | 37 | 11.3 |
| Post graduate and above | 13 | 3.9 |
| **Occupation of Participant** |  |  |
| Agriculture | 68 | 20.6 |
| Service | 67 | 20.3 |
| Business | 27 | 8.2 |
| Housewife | 152 | 46.1 |
| Others | 16 | 4.8 |
| **Earning Status** |  |  |
| Cash only | 94 | 28.5 |
| In-kind only | 33 | 10 |
| Both Cash & in Kind | 24 | 7.3 |
| Not Paid | 179 | 54.2 |
| **Participant Husband Occupation** |  |  |
| Agriculture | 33 | 10 |
| Service | 116 | 35.2 |
| Business | 40 | 12.1 |
| Labour work | 25 | 7.6 |
| Foreign Employment | 113 | 34.2 |
| Others | 3 | 0.9 |
| **Household Head** |  |  |
| Male | 233 | 70.6 |
| Female | 97 | 29.4 |
| **Family Type** |  |  |
| Nuclear | 86 | 26.1 |
| Joint | 244 | 70.6 |
| **Wealth Index** |  |  |
| Lowest | 70 | 21.2 |
| Second | 67 | 20.3 |
| Middle | 54 | 16.4 |
| Fourth | 75 | 22.7 |
| Highest | 64 | 19.4 |

In our Study, majority of the participants (70.6%) lived in joint families, while 26.1% lived in nuclear families. The wealth index was divided into five categories: lowest, second, middle, fourth, and highest like Nepal Demographic Health Survey (NDHS). The distribution of participants across these categories was relatively even, with the largest group (22.7%) falling into the fourth category and smallest group (16.4%) under the middle wealth quintile group.

### 1.2 Maternal health related information of study participants

Table 2 shows the information about the maternal health, study revealed that the majority of participants (62.4%) were multipara, while 37.6% were primipara. A significant proportion one fourth (25.5%) reported a history of miscarriage. More than half (53%) of the respondent are in second trimester of their pregnancy and rest of them are in third trimester. Moreover, an overwhelming majority (98.2%) had attended at least one antenatal care (ANC) checkup, with 53.6% attending four or more checkups. Regarding supplementation, the majority of participants (86.7%) take iron supplements, and 27.2% take multivitamin supplements during their pregnancy journey.

**Table 2:** Maternal health related information.

| **Gravida** | **Frequency (n=330)** | **Percentage (%)** |
|---|---|---|
| Primipara | 124 | 37.6 |
| Multipara | 206 | 62.4 |
| **Miscarriage** |  |  |
| Yes | 84 | 25.5 |
| No | 246 | 74.5 |
| **Pregnancy trimester** |  |  |
| Second | 175 | 53 |
| Third | 155 | 47 |
| **ANC Check up** |  |  |
| Yes | 324 | 98.2 |
| No | 6 | 1.8 |
| **Times of ANC checkup (n=324)** |  |  |
| <4 times | 153 | 46.4 |
| ≥4 times | 177 | 53.6 |
| **Iron Intake** |  |  |
| Yes | 281 | 13.3 |
| No | 43 | 86.7 |
| **Multivitamin intake** |  |  |
| Yes | 88 | 27.2 |
| No | 236 | 72.8 |

### 1.3 Food taboos during pregnancy

Table 3 below provides insights into a common practice among pregnant women: adhering to food taboos, with a significant proportion, approximately 47.9% of participants, reporting such adherence during pregnancy. These food taboos encompass a variety of items, including papaya, honey, Gahat, Jackfruit, Pineapple, banana, Timur, and Pumpkin. Pregnant women often avoid consuming these foods due to concerns over potential complications during pregnancy, fears of adverse effects on fetal health, and a perceived risk of miscarriage

**Table 3:** Pregnancy related food taboos.

| **Food Taboos** | **Frequency (n=330)** | **Percentage (%)** |
|---|---|---|
| Yes | 158 | 47.9 |
| No | 172 | 52.1 |

### 1.4 Knowledge on appropriated nutrition during pregnancy

Table 4 provides a detailed overview of the knowledge levels among respondents regarding various aspects of nutrition during pregnancy. Among the 3303 participant the data indicates that a significant majority, approximately two-thirds or 66.7% of the respondents, demonstrated adequate knowledge on subjects including increasing food intake, identifying sources of iron and calcium, understanding the duration of calcium supplementation, recognizing maternal and fetal complications during pregnancy, and being aware of using iodized salt. In contrast, one-third of the respondents, comprising 33%, exhibited inadequate understanding in these areas. This finding highlights the varying degrees of awareness and understanding among pregnant women regarding crucial aspects of maternal nutrition.

**Table 4:**
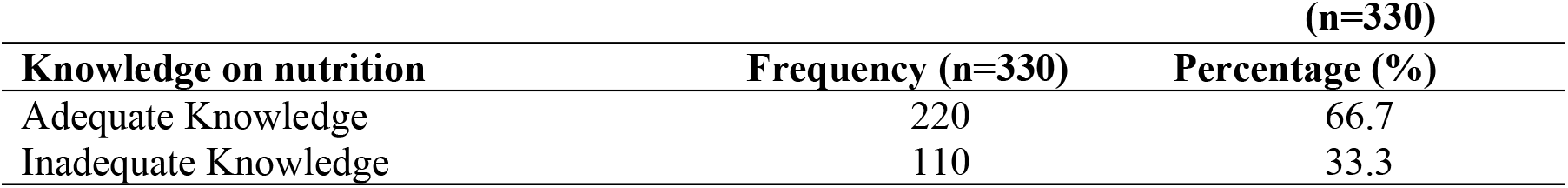
Knowledge on appropriated nutrition during pregnancy.

### 1.5 Women Empowerment

Table 5 illustrates that, among the 330 participants, a significant proportion (53%) reported to have high level of women empowerment, while other 47% indicated lower to moderate level of empowerment.

**Table 5:** Women Empowerment of participant.

| **Women empowerment** | **Frequency (n=330)** | **Percentage (%)** |
|---|---|---|
| High | 175 | 53 |
| Low/Moderate | 155 | 47 |

### 1.6 Household Food Insecurity & household Hunger

Table 6 illustrates that predominant majority (91.8%) of participant reported being food secure, signifying that they possessed adequate access to food to meet their nutritional requirement. Conversely, a smaller proportion (8.2%) indicated experiencing food insecurity, suggesting limited access to sufficient diet in the past one month before the study. The household hunger is zero among the pregnant women in Lamjung district.

**Table 6:**
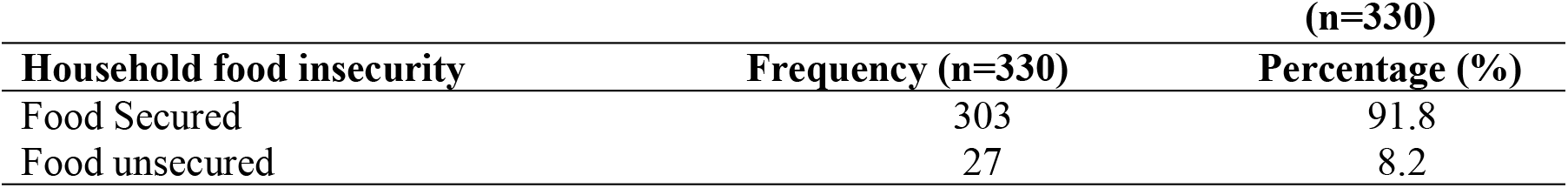
Household Food Insecurity & household Hunger.

| **Household food insecurity** | **Frequency (n=330)** | **Percentage (%)** |
|---|---|---|
| Food Secured | 303 | 91.8 |
| Food unsecured | 27 | 8.2 |

### 1.7 Nutritional indicator of participant

The table 7 outlines the nutritional status of 330 respondent involved in survey. Among these individuals, 20 (6.1%) of the total sample, were identified as undernourished. In contrast, the vast majority, comprising 210 participants (93.9%), were categorized having normal nutritional status.

**Table 7:** Nutritional indicators of participant.

| **Nutritional status** | **Frequency (n=330)** | **Percentage (%)** |
|---|---|---|
| Undernourished | 20 | 6.1 |
| Normal | 210 | 93.9 |

### 1.8 Minimum Dietary diversity and food groups consumptions among Participant

Table 8 depicts the minimum dietary diversity of the expected women. A significant portion of respondents (64.2%) exhibited sufficient dietary diversity, consuming a range of food groups, while a notable proportion (35.8%) showed inadequate minimum dietary diversity. The minimum dietary diversity score was 5.4 with Standard Deviation ±1.5. more than half of the participant (56.1%) consumed junk food during their pregnancy.

**Table 8:** Minimum Dietary diversity score and food groups consumed.

| **Characteristics** | **Frequency (n=330)** | **Percentage (%)** |
|---|---|---|
| Grains, white roots and tubers | 330 | 100 |
| Pulses | 303 | 91.8 |
| Nuts and Seeds | 60 | 18.2 |
| Milk and milk product | 181 | 54.8 |
| Eggs | 110 | 33.3 |
| Meat, Poultry and Fish | 166 | 50.3 |
| Dark green leafy Vegetables | 195 | 59.1 |
| Vitamin A rich fruits and vegetable | 32 | 9.7 |
| Other vegetables | 255 | 77.3 |
| Other fruits | 171 | 51.8 |
| **Minimum Dietary Diversity Status** |  |  |
| Adequate | 212 | 64.2 |
| Inadequate | 118 | 35.8 |
| Mean± SD | 5.4±1.5 |  |
| Junk food consumption |  |  |
| Yes | 185 | 56.1 |
| No | 145 | 43.9 |

All participants reported consuming grains, white roots, and tubers. Pulses were also widely consumed, with 91.8% of participants including them in their diets, indicating a high prevalence of pulse consumption. In contrast, nuts and seeds were less commonly consumed, reported by only 18.2% of participants. Milk and milk products were moderately consumed, with 54.8% of participants reporting consumption, while eggs were taken by 33.3% of participants. Meat and fish were also moderately eaten, reported by fifty percent (50.3%) of participants. A significant majority of participants (59.1%) consumed dark green leafy vegetables, highlighting a relatively high prevalence of intake of these nutrient-dense foods. Conversely, the consumption of vitamin A-rich fruits and vegetables was relatively low, reported by only 9.7% of participants. However, other vegetables (77.3%) and other fruits (51.8%) were consumed by a majority of participants.

### 1.9 Association of Minimum dietary diversity and socioeconomic variable

Table 9 presents the comprehensive outcome of the bivariate analysis conducted using chi-square test and fisher exact test, showing relationship between various explanatory variables and pregnant mother meeting the minimum dietary range.

**Table 9:**
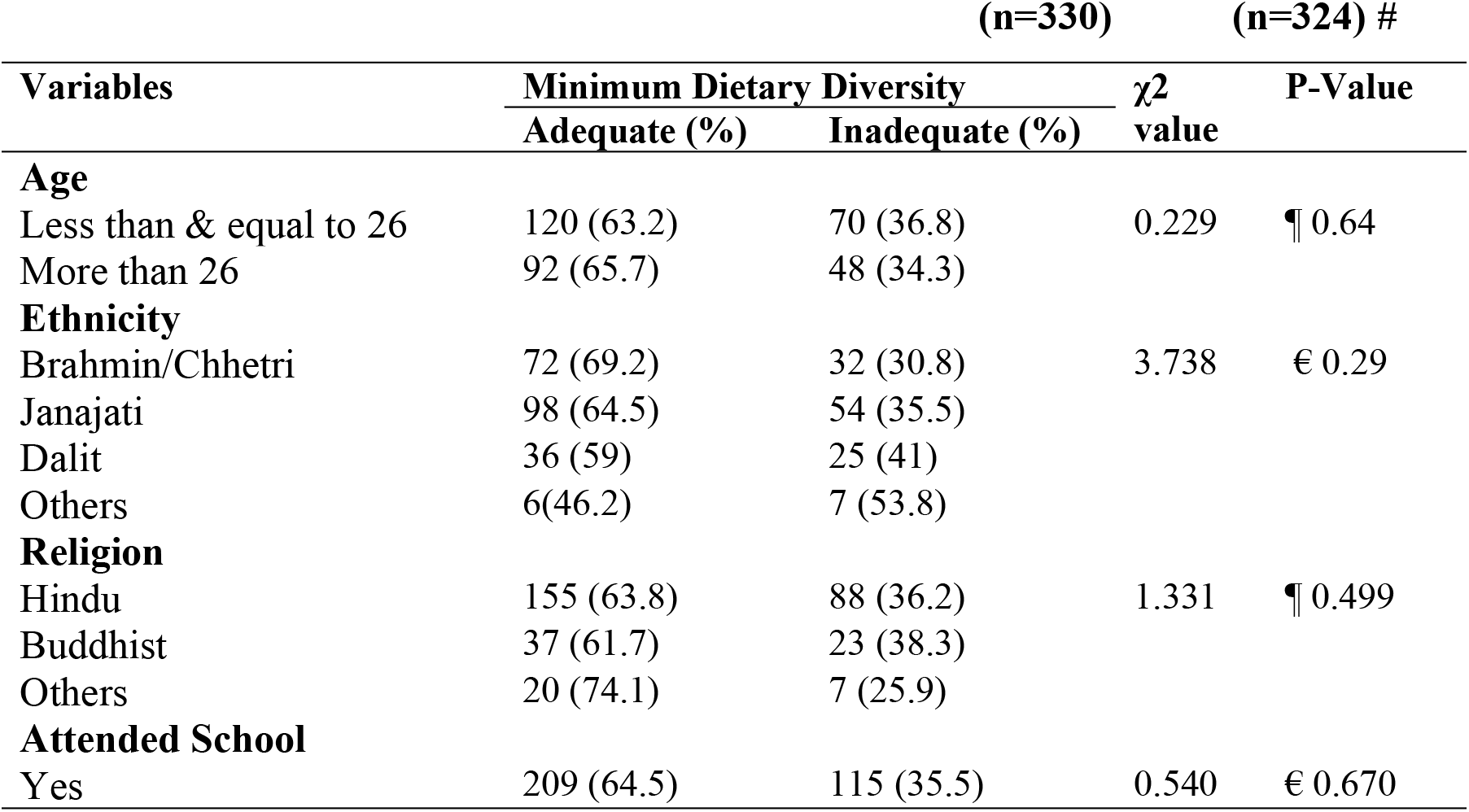
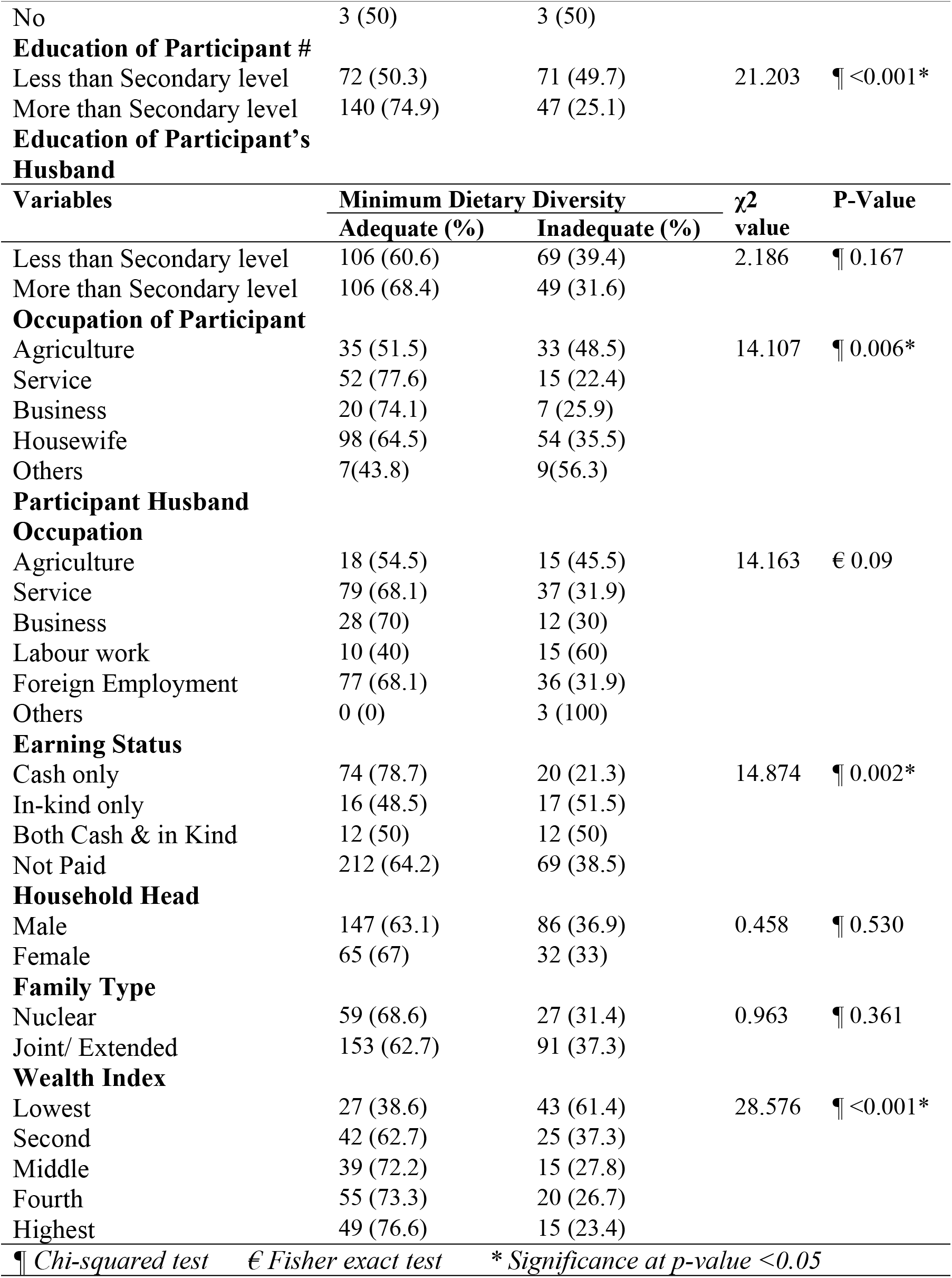
Association of Minimum dietary diversity and socio-economic variable.

Age than or equal to 26 years, 63.2% had adequate dietary diversity, while 36.8% had inadequate diversity. Similarly, among participants aged more than 26 years, 65.7% had adequate dietary diversity, while 34.3% had inadequate diversity. There is slightly higher proportion of participant with adequate dietary diversity in older age group compared to the younger age group. However, age does not show any statistically significant association between age and MDDW (χ2= 0.229; p-value= 0.644). Regarding the ethnicity of the participant adequate dietary diversity among the Brahmin/Chhetri is slightly higher than other but there is no significant association between ethnicity and MDD among participant (χ2= 3.707; p-value= 0.296). individuals with an education level less than secondary, 50.3% had adequate dietary diversity, while 49.7% had inadequate diversity. In contrast, among those with more than a secondary education, 74.9% had adequate dietary diversity, while only 25.1% had inadequate diversity. The chi-square test statistic is 21.203, with a p-value of less than 0.001 indicates a statistically significant association (χ2= 21.203; p-value= <0.00). Similarly, Occupation of the participant shows the statistically significant relation with the MDD (χ2= 14.107; p-value= 0.006).

In households where husbands work in agriculture, 54.5% of women had adequate dietary diversity, while 45.5% had inadequate diversity. Conversely, among households where husbands are engaged in service, 68.1% have adequate dietary diversity, and 31.9% had just opposite. There is no statistically significant association between husband’s occupation and women’s MDD (χ2= 14.163; p-value= 0.09). Regarding earning status, among those receiving cash only, 78.7% had adequate dietary diversity, compared to 21.3% with inadequate choices of food. For participants receiving in-kind only, 48.5% had adequate dietary diversity, and 51.5% had inadequate diversity. Similar trends were observed for those receiving both cash and in-kind, where 50% had adequate dietary diversity, and 50% had inadequate diversity. Lastly, among unpaid participants, 64.2% had adequate dietary diversity, and 35.8% had inadequate diversity. The association between earning status and dietary diversity is also statistically significant. Likewise, the wealth index, a comprehensive measure of economic status, also demonstrates the association with dietary diversity (p-value=<0.001), explaining the profound impact of economic well-being on nutritional intake. Other variable like religion, husband’s education, household head and family type does not show statistical association having p-value >0.05.

### 1.10 Association of MDD and Maternal health of the participant

Table 10 shows the slightly higher dietary diversity among the multipara pregnant female but there is no statistically significant between the MDD and gravida of the pregnant women (χ2= 1.802; p-value= 0.193). Similarly, history of miscarriage also does not show any statistical association with MDD of the study participant (χ2= 2.533; p-value= 0.116). Among expecting women in their second trimester, 58.9% have adequate food, while 41.1% have inadequate diversity. In comparison, among those in their third trimester, 70.3% had adequate dietary diversity. The bivariate analysis reveals a statistically significant association among pregnancy trimester and minimum dietary diversity (χ2= 4.704; p-value= 0.038). Likewise, Antenatal Care visit also shows statistically significant association with MDD (χ2= 8.014; p-value= 0.006). Lastly, multivitamin intake also, shows statistically significant association with the MDD of the participant (χ2= 11.06; p-value= <0.001).

**Table 10:**
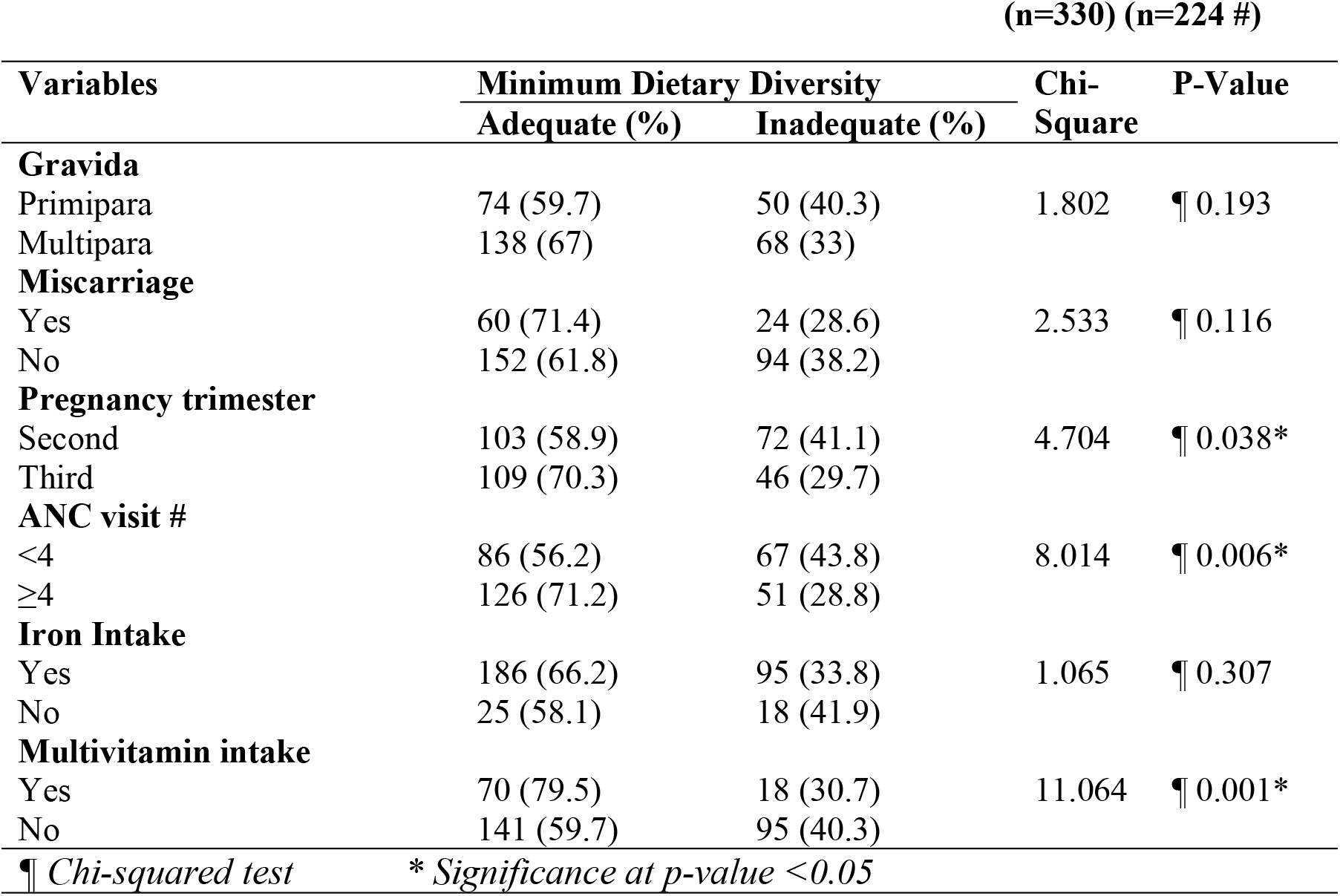
Association of MDD and Maternal health of the participant.

| **Variables** | **Minimum Dietary Diversity** |  | **Chi-Square** | **P-Value** |
|  | **Adequate (%)** | **Inadequate (%)** |  |  |
|---|---|---|---|---|
| **Gravida** |  |  |  |  |
| Primipara | 74 (59.7) | 50 (40.3) | 1.802 | ¶ 0.193 |
| Multipara | 138 (67) | 68 (33) |  |  |
| **Miscarriage** |  |  |  |  |
| Yes | 60 (71.4) | 24 (28.6) | 2.533 | ¶ 0.116 |
| No | 152 (61.8) | 94 (38.2) |  |  |
| **Pregnancy trimester** |  |  |  |  |
| Second | 103 (58.9) | 72 (41.1) | 4.704 | ¶ 0.038* |
| Third | 109 (70.3) | 46 (29.7) |  |  |
| **ANC visit #** |  |  |  |  |
| <4 | 86 (56.2) | 67 (43.8) | 8.014 | ¶ 0.006* |
| ≥4 | 126 (71.2) | 51 (28.8) |  |  |
| **Iron Intake** |  |  |  |  |
| Yes | 186 (66.2) | 95 (33.8) | 1.065 | ¶ 0.307 |
| No | 25 (58.1) | 18 (41.9) |  |  |
| **Multivitamin intake** |  |  |  |  |
| Yes | 70 (79.5) | 18 (30.7) | 11.064 | ¶ 0.001* |
| No | 141 (59.7) | 95 (40.3) |  |  |

*¶ Chi-squared test \* Significance at p-value <0.05*

### 1.11 Association between Food taboos and MDD of participant

Table 11 illustrate that among participants who acknowledged adhering to food taboos, 67.1% had adequate dietary diversity. Conversely, among those who did not adhere to food taboos, 61.6% had adequate dietary diversity. However, chi-square test indicates, there was no statistically significant association between adherence to food taboos and minimum dietary diversity among participant (χ2= 1.069; p-value= 0.358).

**Table 11:** Association between Food taboos and MDD of participant.

| **Variables** | **Minimum Dietary Diversity** |  | **Chi-Square** | **P-Value** |
|  | **Adequate (%)** | **Inadequate (%)** |  |  |
|---|---|---|---|---|
| **Food Taboos** |  |  |  |  |
| Yes | 106 (67.1) | 52 (32.9) | 1.069 | ¶ 0.358 |
| No | 106 (61.6) | 66 (38.4) |  |  |

*¶ Chi-squared test*
*\* Significance at p-value <0.05*

### 1.12 Association between knowledge on nutrition during pregnancy and MDD

Table 12 depicts that participants with adequate knowledge on nutrition, 72.3% had adequate dietary diversity, while 27.7% had inadequate diversity. In contrast, among those with inadequate knowledge on nutrition, 48.2% had adequate dietary diversity, and 51.8% had inadequate diversity. The chi-square test reveals a statistically significant association between knowledge on nutrition and minimum dietary diversity (χ2= 18.528; p-value <0.001), indicating that participants with adequate knowledge on nutrition during pregnancy were more likely to have adequate dietary diversity compared to those with inadequate knowledge.

**Table 12:** Association between knowledge on nutrition during pregnancy and MDD.

| **Variables** | **Minimum Dietary Diversity** |  | **Chi-Square** | **P-Value** |
|  | **Adequate (%)** | **Inadequate (%)** |  |  |
|---|---|---|---|---|
| **Knowledge on nutrition** |  |  |  |  |
| Adequate Knowledge | 159 (72.3) | 61 (27.7) | 18.528 | ¶ <0.001* |
| Inadequate Knowledge | 53 (48.2) | 57 (51.8) |  |  |

*¶ Chi-squared test* *\* Significance at p-value <0.05*

### 1.13 Association between women empowerment and MDD

Table 13 shows that Among participants with high levels of women empowerment, 72% had adequate dietary diversity, while 28% had inadequate diversity. In contrast, among those with low or moderate levels of women empowerment, 55.5% had adequate dietary diversity, and 44.5% had inadequate diversity. This shows slightly higher minimum dietary diversity among the empowered women. The chi-square test shows a statistically significant association between women empowerment and minimum dietary diversity (χ2= 9.761; p-value = 0.002).

**Table 13:** Association between women empowerment and MDD.

| **Variables** | **Minimum Dietary Diversity** |  | **Chi-Square** | **P-Value** |
|  | **Adequate (%)** | **Inadequate (%)** |  |  |
|---|---|---|---|---|
| **Women empowerment** |  |  |  |  |
| High | 126 (72) | 49 (28) | 9.761 | ¶ 0.002* |
| Low/Moderate | 86 (55.5) | 69 (44.5) |  |  |

*¶ Chi-squared test*
*\* Significance at p-value <0.05*

### 1.14 Association between household food insecurity and MDD

Table 12 illustrate that participants from food-secured households, 67.3% had adequate dietary diversity, while 32.7% had inadequate diversity. Conversely, among those from food-unsecured households, only 29.6% had adequate dietary diversity, while 70.4% had inadequate diversity. This also shows that inadequate dietary diversity is much higher in food insecure household. The chi-square test indicates a statistically significant association between household food insecurity and minimum dietary diversity (χ2 = 15.336; p-value <0.001).

**Table 14:**
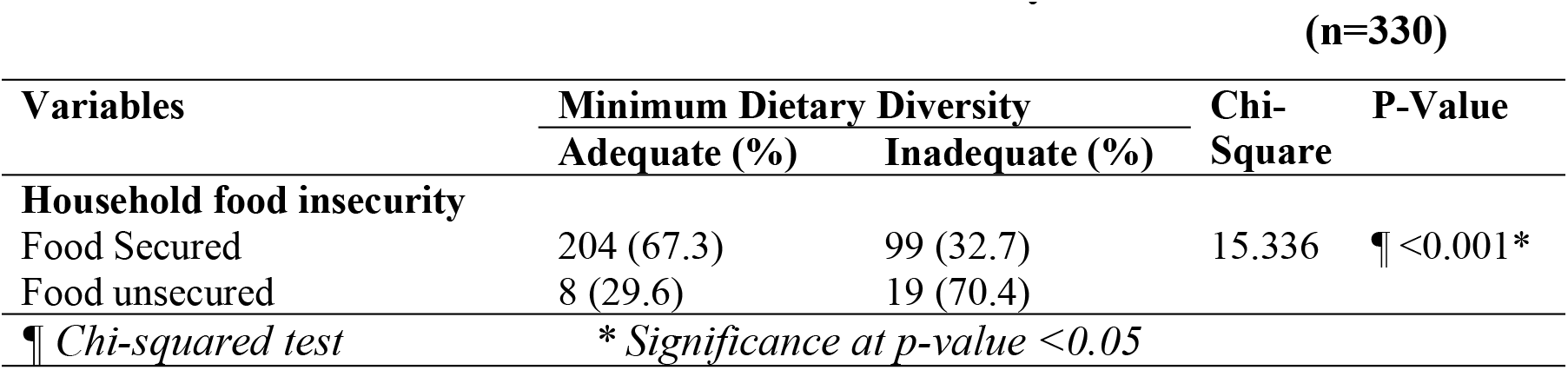
Association between household food insecurity and MDD.

| **Variables** | **Minimum Dietary Diversity** |  | **Chi-Square** | **P-Value** |
|  | **Adequate (%)** | **Inadequate (%)** |  |  |
|---|---|---|---|---|
| **Household food insecurity** |  |  |  |  |
| Food Secured | 204 (67.3) | 99 (32.7) | 15.336 | ¶ <0.001* |
| Food unsecured | 8 (29.6) | 19 (70.4) |  |  |

*¶ Chi-squared test \* Significance at p-value <0.05*

### 1.15 Association between Nutritional status and MDD

Among 330 participants categorized as undernourished, 50% had adequate dietary diversity, while the other 50% had inadequate diversity. In contrast, among those with normal nutritional status, 65.2% had adequate dietary diversity, while 34.8% had inadequate diversity. However, the chi-square test did not reveal a statistically significant association between nutritional status and minimum dietary diversity (χ2 = 1.880; p-value = 0.130).

**Table 15:** Association between Nutritional status and MDD.

| **Variables** | **Minimum Dietary Diversity** |  | **Chi-Square** | **P-Value** |
|  | **Adequate (%)** | **Inadequate (%)** |  |  |
|---|---|---|---|---|
| **Nutritional status** |  |  | 1.880 | ¶ 0.130 |
| Undernourished | 10 (50) | 10 (50) |  |  |
| Normal | 202 (65.2) | 108 (34.8) |  |  |

*¶ Chi-squared test* *\* Significance at p-value <0.05*

### 1.16 Binary and multivariate logistics regression of Minimum dietary diversity and other explanatory variables

The following table illustrates the findings of a statistical analysis exploring the relationships between different factors and minimum dietary diversity among pregnant women in Lamjung. It presents the Crude Odds Ratio (COR) along with its 95% Confidence Interval (CI) and corresponding p-value, indicating the strength and significance of the association before accounting for other factors. Furthermore, it provides the Adjusted Odds Ratio (AOR) with its 95% CI and p-value, demonstrating the association after accounting for other variables.

Findings from our study indicate that individuals with more than secondary education have significantly greater chance of the outcome in comparison to those with less than secondary level (cOR=2.937, 95% CI: 1.844-4.678). likewise, higher level partner’s education i.e. higher than secondary level have 1.4 times higher odds as compared to the education of partner lower than secondary level. Similarly, keeping agriculture as the reference group, in service demonstrate substantially thrice higher odd of consuming diverse diet. On the top of that, individual involved in business exhibits elevated odds (cOR=2.694, 95% CI: 1.008-7.202). Conversely, housewife display slightly increased odds (cOR=1.711, 95% CI: 0.958-3.056) of the MDD compared to the agriculture. Finally, individuals categorized in others mostly student demonstrate lower odds 0.733. Women who earn the cash have 2 times higher odd (cOR= 2.321, 95% CI: 1.302-4.139) of diverse diet in comparison to not paid women.

The wealth index was derived through principal component analysis, with the lowest wealth index serving as the reference category. Individuals classified within the second wealth index category exhibit 2.676 times higher odds (cOR= 2.676, 95% CI: 1.341-5.337) of consuming a diverse food in comparison to those in lowest wealth index category. Similarly, individuals in the middle wealth index category demonstrate four times higher odds (cOR=4.141, 95% CI: 1.926-8.904) of consuming a diverse diet. Furthermore, individuals categorized in the fourth wealth index exhibit significantly increased odds (cOR=4.380, 95% CI: 2.169-8.842), while those in the highest wealth index category demonstrate five times higher odds (cOR= 5.202, 95% CI: 2.452-11.04) of consuming a diverse diet.

Individuals in the third trimester have 1.656 times higher odds (cOR= 1.656, 95% CI: 1.048-2.618) of experiencing the outcome compared to those in the second trimester, indicating a statistically significant association with pregnancy trimester and the Minimum Dietary Diversity (MDD). Similarly, women who are multipara have 1.3 times higher odds of consuming varied diet as compared to the women who are primipara (cOR= 1.37, 95% CI: 0.864-2.176). Likewise, individuals who attended four or more Antenatal Care (ANC) visits exhibit 1.925 times higher odds (cOR= 1.925, 95% CI: 1.220-3.036) of achieving a diverse diet compared to those with fewer visits. Multivitamin intake is also associated with increased odds of the outcome, with individuals who reported taking multivitamins showing 2.620 times greater odds (cOR= 2.62, 95% CI: 1.468-4.678) of meeting MDD criteria compared to non-users.

In our study, individuals categorized as having adequate knowledge demonstrate 2.803 times greater odds (cOR=2.803, 95% CI: 1.741-4.514) of achieving a minimum diverse diet compared to those classified as having inadequate knowledge. Women with a high level of empowerment have 2.063 times higher odds (cOR=2.063, 95% CI: 1.306-3.260) of meeting MDD criteria compared to those with low or moderate levels of empowerment. Finally, households classified as food secured exhibit 4.894 times higher odds (cOR=4.894, 95% CI: 2.07-11.568) of achieving a diverse diet compared to those categorized as food unsecured. These findings underscore the Statistically significant association of education, occupation, wealth index, earning status, pregnancy trimester, ANC visits, multivitamin intake, knowledge level, women’s empowerment, and household food security on minimum dietary diversity having p-value <0.05. Lastly, women who have normal Mid-upper arm circumference have nearly 2 times higher odds of consuming diverse diet as compared to the malnourished one (cOR=1.87; 95% CI: 0.755-4.633).

An examination of collinearity within the dataset was conducted using the Variance Inflation Factor (VIF) test. This analytical method assesses the degree to which independent variables within a regression model are correlated with each other. Results of the VIF test revealed that, there was no evidence of collinearity among any of the independent variables. Specifically, all variables examined showed VIF values below 2, with the highest reported VIF being 2.0. This indicates that the variables in the dataset are relatively independent from one another, mitigating concerns related to multicollinearity.

**Table 16:** Binary and multiple logistics regression of Minimum dietary diversity and other explanatory variables.

| **Variables** | **COR (95% CI)** | **P value** | **AOR (95% CI)** | **P value** |
|---|---|---|---|---|
| **Education of Participant** |  |  |  |  |
| < Secondary level | **Ref** |  | **Ref** |  |
| > Secondary level | 2.94 (1.84-4.68) | <0.00 * | 3.37 (1.65-6.85) | 0.001* |
| **Education of Participant’s husband** |  |  |  |  |
| < Secondary level | **Ref** |  | Ref |  |
| > Secondary level | 1.41 (0.89-2.22) | 0.14 | 0.39 (0.19-0.79) | 0.009* |
| **Occupation of Participant** |  |  |  |  |
| Agriculture | **Ref** | 0.009 * | **Ref** | 0.18 |
| Service | 3.27 (1.55-6.89) | 0.002 | 0.30 (0.67-1.35) | 0.12 |
| Business | 2.69 (1.01-7.20) | 0.048 | 0.26 (0.52-1.34) | 0.11 |
| Housewife | 1.71 (0.96-3.05) | 0.07 | 1.14 (0.39-4.86) | 0.61 |
| Others | 0.73 (0.24-2.19) | 0.58 | 0.49 (0.09-2.61) | 0.40 |
| **Earning Status** |  |  |  |  |
| Cash only | 2.32 (1.30-4.14) | 0.16 | 4.46 (1.02-19.5) | 0.47 |
| In-kind only | 0.59 (0.280-1.2) | 0.004 | 1.00 (0.22-4.43) | 1.00 |
| Both Cash & in Kind | 0.63 (0.27-1.47) | 0.285 | 0.53 (0.13-2.17) | 0.38 |
| Not Paid | **Ref** | 0.003* | **Ref** | 0.05* |
| **Wealth Index** |  |  |  |  |
| Lowest | **Ref** | <0.001* | **Ref** | 0.03* |
| Second | 2.67 (1.34-5.34) | < 0.005 | 2.37 (1.01-5.56) | 0.04 |
| Middle | 4.14 (1.92-8.90) | < 0.001 | 3.18 (1.26-8.03) | 0.01 |
| Fourth | 4.38 (2.17-8.84) | < 0.001 | 3.20 (1.36-7.55) | 0.008 |
| Highest | 5.20 (2.45-11.0) | < 0.001 | 3.94 (1.48-10.4) | 0.006 |
| **Gravida** |  |  |  |  |
| Primipara | **Ref** |  | **Ref** |  |
| Multipara | 1.37 (0.86-2.17) | 0.18 | 1.04 (0.52-2.08) | 0.91 |
| **Miscarriage** |  |  |  |  |
| Yes | 1.54 (0.90-2.65) | 0.113 | 1.52 (0.75-3.08) | 0.24 |
| No | **Ref** |  | **Ref** |  |
| **Pregnancy trimester** |  |  |  |  |
| Second | **Ref** |  | **Ref** |  |
| Third | 1.65 (1.05-2.62) | 0.031 * | 1.18 (0.53-2.65) | 0.68 |
| **ANC visit** |  |  |  |  |
| <4 | **Ref** |  | **Ref** |  |
| ≥4 | 1.92 (1.22-3.03) | 0.005 * | 1.99 (0.88-4.50) | 0.09 |
| **Multivitamin intake** |  |  |  |  |
| Yes | 2.62 (1.47-4.68) | 0.001 * | 2.08 (1.06-4.09) | 0.03* |
| No | **Ref** |  | **Ref** |  |
| **Knowledge on nutrition** |  |  |  |  |
| Adequate Knowledge | 2.80 (1.74-4.51) | <0.001* | 1.34 (0.70-2.53) | 0.37 |
| Inadequate Knowledge | **Ref** |  | **Ref** |  |
| **Women empowerment** |  |  |  |  |
| High | 2.06 (1.30-3.26) | 0.002 * | 1.59 (0.84-2.99) | 0.155 |
| Low/Moderate | **Ref** |  | **Ref** |  |
| **Household food insecurity** |  |  |  |  |
| Food Secured | 4.89 (2.07-11.5) | <0.000* | 1.78 (0.59-5.39) | 0.31 |
| Food unsecured | **Ref** |  |  |  |
| **Nutritional Status** |  |  |  |  |
| Undernourished | **Ref** |  | **Ref** |  |
| Normal | 1.87 (0.75-4.63) |  | 0.88 (0.28-2.78) | 0.83 |

*cOR= Crude Odds ratio| aOR= Adjusted odds ratio| \* Significance at p-value <0.05*

In multivariate logistics regression analysis, education of the participant, occupation of the participant, earning status, wealth quintile, ANC checkup, trimester, Multivitamin intake, knowledge on nutrition during pregnancy, women empowerment and household food insecurity were placed in the model and subjected for the analysis in SPSS. The Hosmer-Lemeshow test (HL test) for goodness of fit suggest that there wasn’t enough evidence to say this model was a poor fit as p-value was greater than 0.05 (i.e. p= 0.521). The negelkerke’s R^2^ is 0.295, so 29.5 % of the variability in Minimum dietary diversity is explained by the independent variable included in multivariate logistics regression. Through the enter methods, only four variables were found to have statistical significance with minimum dietary diversity, which include occupation of the participant, earning status of the participant, wealth quintile index and multivitamin intake during the pregnancy, keeping the other things constant.

The regression line is,

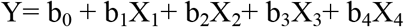

Minimum dietary diversity= –2.119+ 1.216 (Education of participant) + –941 (Education of participant’s husband + 1.49 (Earning status of participant) + 0.866 (second wealth index) + 1.158 (Middle wealth quintile) + 1.163 (Fourth wealth quintile) + 1.372 (Upper wealth quintile) + 0.733 (Vitamin supplementation).

The adjusted odds of having a diversified diet were doubled among women with education surpassing secondary level compared to those with education below secondary level (aOR=3.37, 95% CI: 1.65-6.87). similarly chances of varied diet decreased with 0.39 times as the education of husband is higher than secondary level (aOR= 0.39, 95% CI: 0.19-0.79). Likewise, the chances of having a varied diet were almost quintupled among women earning a regular income compared to those not receiving any payment (aOR= 4.46, 95% CI: 1.019-19.54). Women hailing from more affluent households were 4 times more likely to consume a diversified diet than those from lower-income households (aOR=3.94, 95% CI: (1.48-10.46). Moreover, women who reported using multivitamins had twice the probability of having a diversified diet compared to those who did not use multivitamins (aOR= 2.082, 95% CI: 1.06-4.09).

## DISCUSSION

The present study adds to a relatively small but expanding body of research that investigates the influence of socioeconomic factors, maternal characteristics, food taboos, nutritional knowledge, women’s empowerment, and household food insecurity on dietary patterns during pregnancy. By examining these diverse factors in relation to dietary intake during gestation, this research contributes to the ongoing exploration of the complex interplay between various socio-demographic and contextual variables and maternal minimum dietary diversity. In doing so, it aims to deepen our understanding of the multitude of factors that may shape dietary behaviors among pregnant women, thereby informing efforts to develop targeted interventions and support strategies aimed at promoting optimal maternal and fetal health outcomes. We found several factors including Education, occupation, earning status of participant, wealth index, pregnancy trimester, ANC visit, multivitamin intake, knowledge on nutrition, women empowerment and household food insecurity.

Our investigation showed that study participant residing in specific region of Nepal shows slightly higher level of dietary diversity compared to the national average reported in the finding from recent NDHS of 2022 (52), this may be because we have excluded the pregnant women of first trimester where food aversion and food taboos are high. However, despite this relative improvement, the observed dietary diversity remains below our anticipated levels. This discovery holds significance as studies have established a clear link between insufficient nutrition during such vulnerable periods and negative consequences such as low birth weight, premature birth, small gestational age, and elevated rates of infant mortality (59), (46). Thus, while there has been some progress, there is still a critical need to enhance dietary diversity among women in this region to mitigate adverse pregnancy and birth outcomes.

Average dietary diversity score in this study is higher compared to the scores of pregnant women from Somalia 4.93 ± 2.56 (60), but lower compared to study done in south Ethiopia i.e. 7 ±1.3 (61). The variance observed could potentially stem from variations in the duration of the study period, encompassing seasonal dynamics during data collection, disparities in geographical locations, and divergences in socio-cultural contexts. The elevated average dietary diversity could be attributed to the increased availability of wide range of seasonal fruits and vegetables during the data collection time. Similarly, nationally representative studies conducted in both Nepal (52) and its rural regions (33) have consistently documented instances of low dietary diversity scores. This means that around half of the pregnant women might not get enough essential nutrients. Also, the finding shows that they don’t eat wide range of healthy food beyond basic staples (33). There is infrequent intake of nuts, seeds, eggs, meat, vitamin A rich fruits and vegetables and other vegetables which has also been reported in the study done in Nepal (52), Bangladesh (62), Somalia (60) and other low and middle income countries like Rwanda (50), India (30). Therefore, regular inclusion of food like egg and meat should be done on regular basis because it is abundance of protein and choline which supports fetal brain, nervous system and musculoskeletal system development and function (63). Likewise, vitamin A is crucial for physiological functions like vision, immune system function and cell differentiation and intake during pregnancy reduced the risk of congenital malformation (64) but the intake is very low here in our context. Lastly, Fruits and vegetables provide vital nutrients like vitamins C and E, folate, potassium, and antioxidants, crucial for fetal development. Folate, especially, is essential for preventing neural tube defects and ensuring proper neural tube closure in early embryonic development (65). It is crucial for policymakers to prioritize the promotion of egg production and consumption, along with ensuring year-round access to vitamin and mineral enrich fruits and vegetable throughout the year, especially among low-income households and women. While program should be placed on supporting newly pregnant women to ensure that all target groups receive fair attention.

This study revealed that pregnant women with advanced levels of education and partner’s education had a greater likelihood of attaining minimum dietary diversity, as evidenced by both bivariate and multivariate logistic regression analyses. This aligns with result from studies carried out in Nepal (33), India (34) and Ghana (35). The reason for this similarity may be attributed to the fact that higher education levels often associate with greater knowledge about nutrition and access to diverse food options. Additionally, educated women may have better decision-making abilities regarding food choices, leading to improved dietary diversity. In contrast, this study did not find any association between age and Minimum Dietary Diversity (MDD) among pregnant women, which is similar to findings from Ghana (32) but differs from studies conducted in southern Ethiopia (31) and India (30). The absence of association between age and MDD in this study might be due to dietary habits and food access may be influenced more strongly by socioeconomic factors rather than age alone. Additionally, cultural differences and variations in dietary practices could also contribute to the discrepancy in findings regarding the relationship between age and MDD.

This research didn’t find any association between maternal minimum dietary diversity and family type, which differs from what studies in India(30) and Nepal (33). This disparity in finding could arise from a range of factors linked to cultural norms, economic condition. Family structure and dynamics might impact how food is accessed, its availability, and the dietary decisions made, all in varying ways depending on the context. Moreover, differences in how studies were conducted, who was involved, and how family type was defined could also play a role in why we see discrepancies in how maternal minimum dietary diversity relates to family type. Maternal minimum dietary diversity was associated with occupation of participant and higher among women who were engaged in service and business, compared to those who are in agriculture in bivariate analysis. Similar kind of finding has been shown by the research held in Ethiopia (36) and Kenya (37). Also earning status of the women is associated with the minimum dietary diversity (33). Women engaged in service and business sectors may have greater access to diverse food options and financial resources to purchase nutritious foods compared to those in agriculture, who may rely more on home-produced or staple foods. Similarly, women with higher earning statuses may have increased purchasing power, allowing them to afford a wider variety of foods, contributing to greater dietary diversity.

Husband occupation does not show any association in our study. The contrast result have been shown by the study done in Ethiopia (38). Our research uncovered that women belonging to affluent household were highly inclined to adopt a diversified food compared to their counterparts from economically disadvantaged background. This trend is similar to the other studies conducted in Terai region of Nepal (66), Kenya (37), Ghana (41), Vietnam, Ethiopia, Bangladesh (40), (39). These result follows Bennett’s Law, law suggests that when people have more money, they tend to buy a wider variety of foods (67). This means they can afford different kinds of fruits, vegetables, and other nutritious options. In short, having more money allows people to eat a healthier and more diverse diet.

The stage of pregnancy trimester is associated to diversified diet, with participant in their last trimester having higher chance of consuming a diverse diet compared to those in the second trimester. However, a study from Ghana has reported contrasting results (32). The difference in findings could be due to various factors such as cultural practices, dietary habits, and socioeconomic status among pregnant women in different regions. Additionally, differences in study methodologies and sample characteristics may also contribute to the varying results. Also, attending antenatal care (ANC) visits was shown to be linked with achieving minimum diversified diet in bivariate analysis. Additionally, consuming multivitamins was positively linked to having a diverse diet in both bivariate and multivariate analysis. However, there was no significant association found between adhering to food taboos and achieving Minimum Dietary Diversity for Women (MDDW). Similar results were reported in survey carried out in Nepal and China. These findings from our study suggest, regular ANC visits and he consumption of multivitamins might contribute to enhancing dietary variety among pregnant women.

The compliance with food taboos does not appear to have significant association with the attainment of Minimum Diversified diet. Among the pregnant women interviewed, food taboos were predominantly adhered to during the initial trimester of pregnancy, with a notable decline in adherence thereafter. Despite the presence of these taboos, individuals sought out alternative food options within the same food groups to replace the prohibited items. This adaptive behavior suggests that while food taboos may impact dietary choices during pregnancy, they do not significantly affect the overall diversity and intake of adequate nutrient. This observation is consistent with results from a comparative study conducted in China and Nepal, which similarly did not detect any notable differences in nutritional intake between pregnant women following dietary taboos and those who did not.

In this study women who possess sufficient knowledge regarding proper nutrition during the period of caring the fetus in worm are more inclined to have a diversified food in comparison to those lacking such knowledge. This trend is consistent with previous research conducted in Bangladesh (42) and India (43). These findings underscore the importance of behavior change communication interventions targeted at promoting adequate diets during pregnancy. Encouragingly, they suggest that interventions aimed at enhancing knowledge about nutrition during this critical life stage can positively influence dietary habits, potentially leading to improved maternal and fetal health outcomes.

The consumption of diverse food is associated with women’s empowerment, characterized by factors such as participation in household decision-making, engagement in community groups, earning income, land ownership, and level of Qualification. Our study findings indicate that women with greater levels of empowerment were notably more inclined to maintain a diverse diet during pregnancy. This trend mirrors findings from studies conducted in Ghana (47), Nepal (46) and Northern Benin (45). These collective observations highlight the importance of women’s empowerment in influencing dietary choices during this period as well as beyond. They suggest that when women have greater agency and resources, they are better equipped to access and make decisions regarding a varied and nutritious diet, potentially leading to improved maternal and fetal health outcomes.

Household food insecurity usually starts with concerns about food shortages, leading to compromises in dietary quality and variety. Under severe circumstances, food scarcity may restrict the amount of food consumed. In such instances, intra-household food distribution is affected, frequently impacting women’s diets initially (54). Women give precedence to meeting the nutritional requirements of family members over their own, utilizing decision-making authority or resource control to achieve this. (68). In our studies shows the association between the household food insecurity and minimum dietary diversity in bivariate analysis and higher odd of consuming diverse diet in food secure area as compared to the insecure area. Similar finding has been shown by the study done in Malawi (69). There is a need for intervention targeting food insecurity, such as food assistance program and efforts to empower women in decision-making regarding food resources. Those action can improve the dietary diversity and overall outcome of mother, baby and families.

### 6.1 Conclusion

The study showed several factors associated with the minimum dietary diversity among the pregnant women. Dietary diversity among the pregnant women of Lamjung is quite high than the national averages. Firstly, a significant proportion of the participants demonstrated adequate dietary diversity, with 64.2% reporting consuming a variety of food groups. However, a notable proportion (35.8%) exhibited inadequate dietary diversity. The mean dietary diversity score was calculated at 5.4 with a standard deviation of ±1.5. Key dietary components such as grains, white roots, tubers, and pulses were widely consumed among the participants, indicating a high prevalence of consumption. Conversely, nuts, seeds, and vitamin A-rich fruits and vegetables were reported less frequently. This study showed significant associations between various socio-economic and demographic factors and MDD. Factors such as education level, earning status, wealth index, pregnancy trimester, antenatal care visits, multivitamin intake, nutrition knowledge, women’s empowerment, and household food security were found to be significantly associated with meeting the MDD in bivariate logistics regression analysis. After adjusting the variable only education of the participant, education of participant’s husband, earning status of the participant, wealth quintile index and multivitamin are found associated with MDD.

In conclusion, promoting adequate dietary diversity among pregnant women requires a comprehensive approach that addresses various socio-economic and healthcare determinants. Enhancing educational opportunities, improving access to healthcare services, promoting women’s empowerment, and addressing household food insecurity are crucial steps in ensuring optimal maternal nutrition and health outcomes during pregnancy. By addressing these factors, healthcare providers, policymakers, and community stakeholders can work towards improving dietary diversity and promoting the well-being of both mothers and their unborn children.

## Data Availability

yes

---

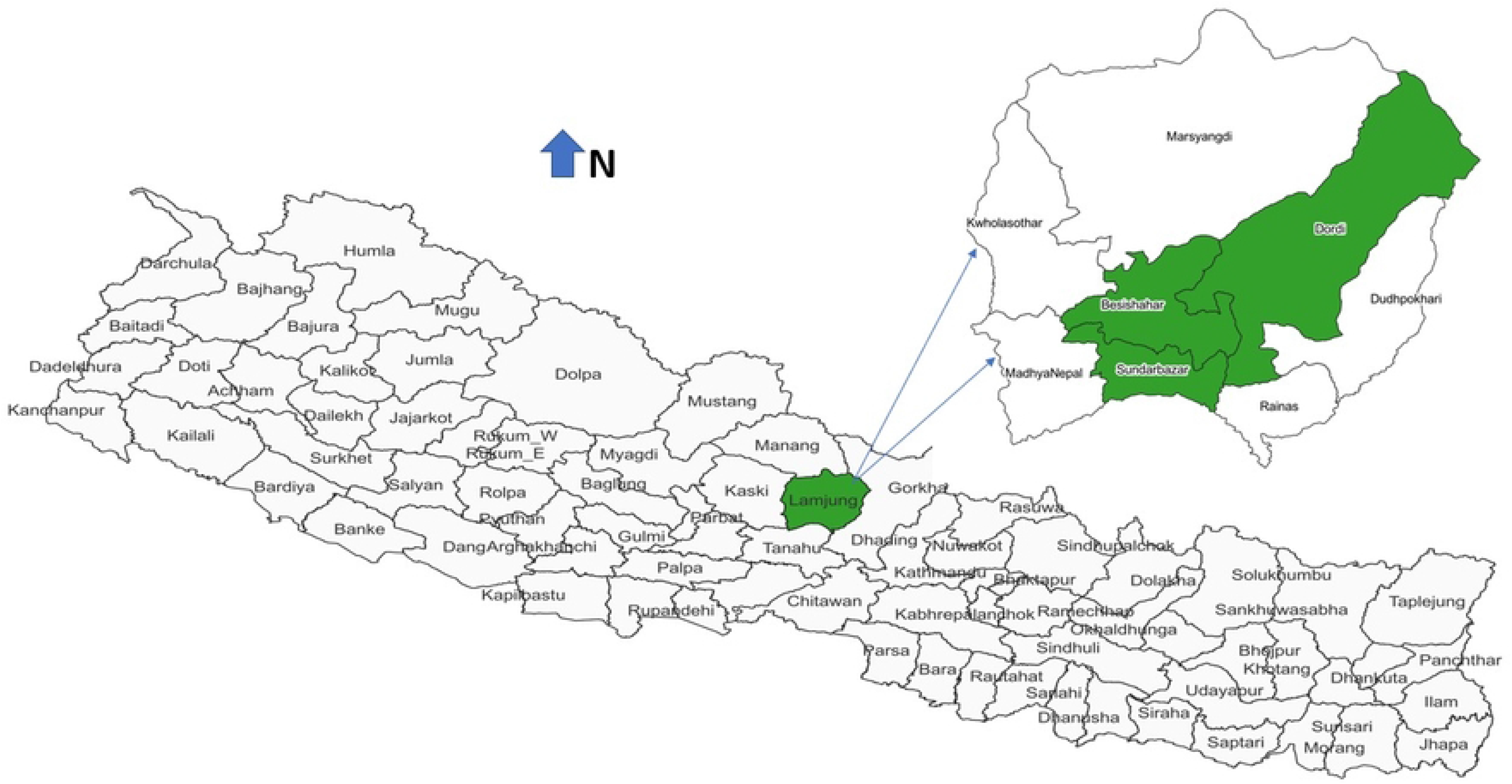

## References

1. Bhatia P, Chhabra S. Physiological and anatomical changes of pregnancy: Implications for anaesthesia. Indian J Anaesth. 2018 Sep;62(9):651–7.

2. Nguyen PH, Sanghvi T, Tran LM, Afsana K, Mahmud Z, Aktar B, et al. The nutrition and health risks faced by pregnant adolescents: Insights from a cross-sectional study in Bangladesh. PLOS ONE. 2017 Jun 8;12(6):e0178878.

3. Good Maternal Nutrition The best start in life.

4. Kennedy GL, Pedro MR, Seghieri C, Nantel G, Brouwer I. Dietary Diversity Score Is a Useful Indicator of Micronutrient Intake in Non-Breast-Feeding Filipino Children. J Nutr. 2007 Feb 1;137(2):472–7.

5. Christian P, Mullany LC, Hurley KM, Katz J, Black RE. Nutrition and maternal, neonatal, and child health. Semin Perinatol. 2015 Aug;39(5):361–72.

6. Wondmeneh TG. Dietary diversity practice and its influencing factors among pregnant women in Afar region of Ethiopia: mixed method study. BMC Pregnancy Childbirth. 2022 Apr 6;22(1):291.

7. Nnam NM. Improving maternal nutrition for better pregnancy outcomes. Proc Nutr Soc. 2015 Nov;74(4):454–9.

8. Black RE, Victora CG, Walker SP, Bhutta ZA, Christian P, Onis M de, et al. Maternal and child undernutrition and overweight in low-income and middle-income countries. The Lancet. 2013 Aug 3;382(9890):427–51.

9. Preventing early pregnancy and poor reproductive outcomes among adolescents in developing countries [Internet]. [cited 2023 Mar 10]. Available from: https://www.who.int/publications-detail-redirect/9789241502214

10. Gernand AD, Schulze KJ, Stewart CP, West KP, Christian P. Micronutrient deficiencies in pregnancy worldwide: health effects and prevention. Nat Rev Endocrinol. 2016 May;12(5):274– 89.

11. FINAL_draft_2_17Dec_Post_2015_Measurements_and_Accountability_on_Results_for_ Nutrition.pdf [Internet]. [cited 2023 Jan 10]. Available from: http://www.unscn.org/files/Publications/FINAL_draft_2_17Dec_Post_2015_Measurements_and_Accountability_on_Results_for_Nutrition.pdf

12. Arimond M, Wiesmann D, Becquey E, Carriquiry A, Daniels M, Deitchler M, et al. Dietary Diversity as a Measure of the Micronutrient Adequacy of Women’s Diets in Resource-Poor Areas: Summary of Results from Five Sites.

13. Minimum Dietary Diversity for Women-A Guide to Measurement.

14. Lee SE, Talegawkar SA, Merialdi M, Caulfield LE. Dietary intakes of women during pregnancy in low– and middle-income countries. Public Health Nutr. 2013 Aug;16(8):1340–53.

15. Desyibelew HD, Dadi AF. Burden and determinants of malnutrition among pregnant women in Africa: A systematic review and meta-analysis. PLoS ONE. 2019 Sep 6;14(9):e0221712.

16. Zerfu TA, Biadgilign S. Pregnant mothers have limited knowledge and poor dietary diversity practices, but favorable attitude towards nutritional recommendations in rural Ethiopia: evidence from community-based study. BMC Nutr. 2018 Dec 20;4:43.

17. Weldehaweria NB, Misgina KH, Weldu MG, Gebregiorgis YS, Gebrezgi BH, Zewdie SW, et al. Dietary diversity and related factors among lactating women visiting public health facilities in Aksum town, Tigray, Northern Ethiopia. BMC Nutr. 2016 Jul 7;2(1):38.

18. Fact sheets – Malnutrition [Internet]. [cited 2023 Jan 11]. Available from: https://www.who.int/news-room/fact-sheets/detail/malnutrition

19. Nutrition [Internet]. [cited 2023 Jan 11]. Available from: https://www.who.int/health-topics/nutrition

20. Zhang J, Li Q, Song Y, Fang L, Huang L, Sun Y. Nutritional factors for anemia in pregnancy: A systematic review with meta-analysis. Front Public Health. 2022 Oct 14;10:1041136.

21. Torheim LE, Ferguson EL, Penrose K, Arimond M. Women in Resource-Poor Settings Are at Risk of Inadequate Intakes of Multiple Micronutrients. J Nutr. 2010 Nov 1;140(11):2051S–2058S.

22. Nepal National Micronutrient Status Survey Report 2016 [Internet]. [cited 2023 Jan 11]. Available from: https://www.unicef.org/nepal/reports/nepal-national-micronutrient-status-survey-report-2016

23. Bhandari S, Banjara MR. Micronutrients Deficiency, a Hidden Hunger in Nepal: Prevalence, Causes, Consequences, and Solutions. Int Sch Res Not. 2015 Jan 15;2015:276469.

24. Pradhan A. Nepal Demographic and Health Survey 2022: Key Indicators Report.

25. NDHS 2016 key findings.pdf [Internet]. [cited 2023 Jan 13]. Available from: https://nepal.unfpa.org/sites/default/files/pub-pdf/NDHS%202016%20key%20findings.pdf

26. Paudel D, Thapa A, Shedain PR, Paudel B. Trends and determinants of neonatal mortality in Nepal: Further analysis of the Nepal Demographic and Health Surveys, 2001-2011. 2013 Mar 1 [cited 2023 Jan 13]; Available from: https://www.dhsprogram.com/publications/publication-fa75-further-analysis.cfm

27. Jiang T, Christian P, Khatry SK, Wu L, West KP. Micronutrient deficiencies in early pregnancy are common, concurrent, and vary by season among rural Nepali pregnant women. J Nutr. 2005 May;135(5):1106–12.

28. Suaahara II, Good Nutrition Program, Annual Survey Year Three (2019) – Nepal | ReliefWeb [Internet]. [cited 2023 Jan 17]. Available from: https://reliefweb.int/report/nepal/suaahara-ii-good-nutrition-program-annual-survey-year-three-2019

29. multisectoral-nutrition-programs.pdf [Internet]. [cited 2023 Feb 19]. Available from: https://un.org.np/sites/default/files/doc_publication/multisectoral-nutrition-programs.pdf

30. Gokhale D, Rao S. Socio-economic and socio-demographic determinants of diet diversity among rural pregnant women from Pune, India. BMC Nutr. 2022 Jul 5;8:54.

31. Gudeta TG, Terefe AB, Mengistu GT, Sori SA. Determinants of Dietary Diversity Practice among Pregnant Women in the Gurage Zone, Southern Ethiopia, 2021: Community-Based Cross-Sectional Study. Obstet Gynecol Int. 2022 May 9;2022:8086793.

32. Gyimah LA, Annan RA, Apprey C, Edusei A, Aduku LNE, Asamoah-Boakye O, et al. Dietary diversity and its correlates among pregnant adolescent girls in Ghana. PLoS ONE. 2021 Mar 8;16(3):e0247979.

33. Shrestha V, Paudel R, Sunuwar DR, Lyman ALT, Manohar S, Amatya A. Factors associated with dietary diversity among pregnant women in the western hill region of Nepal: A community based cross-sectional study. PloS One. 2021;16(4):e0247085.

34. Jin Y, Talegawkar SA, Sedlander E, DiPietro L, Parida M, Ganjoo R, et al. Dietary Diversity and Its Associations with Anemia among Women of Reproductive Age in Rural Odisha, India. Ecol Food Nutr. 2022;61(3):304–18.

35. Saaka M, Mutaru S, Osman SM. Determinants of dietary diversity and its relationship with the nutritional status of pregnant women. J Nutr Sci. 2021 Mar 2;10:e14.

36. Tilahun AG, Kebede AM. Maternal minimum dietary diversity and associated factors among pregnant women, Southwest Ethiopia, 2021. BMC Nutr. 2021 Oct 28;7(1):66.

37. Kiboi W, Kimiywe J, Chege P. Determinants of dietary diversity among pregnant women in Laikipia County, Kenya: a cross-sectional study. BMC Nutr. 2017 Feb 1;3(1):12.

38. Geta TG, Gebremedhin S, Omigbodun AO. Dietary Diversity Among Pregnant Women in Gurage Zone, South Central Ethiopia: Assessment Based on Longitudinal Repeated Measurement. Int J Womens Health. 2022 Apr 24;14:599–615.

39. Nguyen PH, Avula R, Ruel MT, Saha KK, Ali D, Tran LM, et al. Maternal and Child Dietary Diversity Are Associated in Bangladesh, Vietnam, and Ethiopia. J Nutr. 2013 Jul 1;143(7):1176–83.

40. Na M, Mehra S, Christian P, Ali H, Shaikh S, Shamim AA, et al. Maternal Dietary Diversity Decreases with Household Food Insecurity in Rural Bangladesh: A Longitudinal Analysis. J Nutr. 2016 Oct 1;146(10):2109–16.

41. Saaka M. Maternal Dietary Diversity and Infant Outcome of Pregnant Women in Northern Ghana. Int J Child Health Nutr. 2012 Dec 1;1.

42. Nguyen PH, Sanghvi T, Kim SS, Tran LM, Afsana K, Mahmud Z, et al. Factors influencing maternal nutrition practices in a large scale maternal, newborn and child health program in Bangladesh. PLoS ONE. 2017 Jul 10;12(7):e0179873.

43. Nguyen PH, Kachwaha S, Avula R, Young M, Tran LM, Ghosh S, et al. Maternal nutrition practices in Uttar Pradesh, India: Role of key influential demand and supply factors. Matern Child Nutr. 2019 Jun 18;15(4):e12839.

44. Amugsi DA, Lartey A, Kimani-Murage E, Mberu BU. Women’s participation in household decision-making and higher dietary diversity: findings from nationally representative data from Ghana. J Health Popul Nutr [Internet]. 2016 [cited 2023 Feb 22];35. Available from: https://www.ncbi.nlm.nih.gov/pmc/articles/PMC5026004/

45. Association Between Women’s Empowerment and Maternal and Child Nutrition in Kalalé District of Northern Benin – Halimatou Alaofè, Min Zhu, Jennifer Burney, Rosamond Naylor, Taren Douglas, 2017 [Internet]. [cited 2023 Feb 22]. Available from: https://journals.sagepub.com/doi/10.1177/0379572117704318?url_ver=Z39.88-2003&rfr_id=ori:rid:crossref.org&rfr_dat=cr_pub%20%200pubmed

46. Malapit HJL, Kadiyala S, Quisumbing AR, Cunningham K, Tyagi P. Women’s Empowerment Mitigates the Negative Effects of Low Production Diversity on Maternal and Child Nutrition in Nepal. J Dev Stud. 2015 Aug 3;51(8):1097–123.

47. Ross KL, Zereyesus YA, Shanoyan A, Amanor-Boadu V. The Health Effects of Women Empowerment: Recent Evidence from Northern Ghana. 2015;(1).

48. Gao H, Stiller CK, Scherbaum V, Biesalski HK, Wang Q, Hormann E, et al. Dietary Intake and Food Habits of Pregnant Women Residing in Urban and Rural Areas of Deyang City, Sichuan Province, China. Nutrients. 2013 Jul 31;5(8):2933–54.

49. Krasovec K. Maternal nutrition and pregnancy outcomes: anthropometric assessment. No Title [Internet]. [cited 2024 Mar 11]; Available from: https://cir.nii.ac.jp/crid/1130282273361402368

50. Uwase A, Nsereko E, Pillay N, Levin J. Dietary diversity and associated factors among pregnant women in the Southern Province of Rwanda: A facility-based cross-sectional study. PLOS ONE. 2024 Feb 23;19(2):e0297112.

51. Pourhoseingholi MA, Vahedi M, Rahimzadeh M. Sample size calculation in medical studies. Gastroenterol Hepatol Bed Bench. 2013;6(1):14–7.

52. nepal demographic and health survey 2022 – Google Search [Internet]. [cited 2023 Sep 24].

53. Nepal [Internet]. Equity Tool. [cited 2023 Nov 22]. Available from: https://www.equitytool.org/nepal-2/

54. Coates J, Swindale A, Bilinsky P. Household Food Insecurity Access Scale (HFIAS) for Measurement of Food Access: Indicator Guide: Version 3: (576842013-001) [Internet]. American Psychological Association; 2007 [cited 2023 Mar 6]. Available from: http://doi.apa.org/get-pe-doi.cfm?doi=10.1037/e576842013-001

55. Fautsch Macías Y, Glasauer P. Guidelines for assessing nutrition-related knowledge, attitudes and practices: KAP manual. Rome: FAO; 2014. 180 p.

56. Zelalem A, Endeshaw APM, Awoke M, Shiferaw S, Yirgu R. Effect of Nutrition Education on Pregnancy Specific Nutrition Knowledge and Healthy Dietary Practice among Pregnant Women in Addis Ababa. Clin Mother Child Health. 2017 Jul 25;14:1000265.

57. Ballard T, Coates J, Swindale A, Deitchler M. Household Hunger Scale: Indicator Definition and Measurement Guide.

58. Tableau Software [Internet]. [cited 2023 Mar 7]. The DHS Program Gender Dashboard. Available from: https://public.tableau.com/views/TheDHSProgramGenderDashboard/Menu?:embed=y&:showVizHome=no&:host_url=, https://%3A%2F%2Fpublic.tableau.com%2F&:embed_code_version=3&:tabs=no&:toolbar=yes&:animate_transition=yes&:display_static_image=no&:display_spinner=no&:display_overlay=yes&:display_count=yes&:language=en-US&publish=yes&:loadOrderID=0

59. Madzorera I, Isanaka S, Wang M, Msamanga GI, Urassa W, Hertzmark E, et al. Maternal dietary diversity and dietary quality scores in relation to adverse birth outcomes in Tanzanian women. Am J Clin Nutr. 2020 Sep 1;112(3):695–706.

60. Mohammed F, Abdirizak N, Jibril A, Oumer A. Correlates of minimum dietary diversity among pregnant women on antenatal care follow up at public health facility in Puntland, Somalia. Sci Rep. 2023 Dec 11;13:21935.

61. Determinants of Dietary Diversity among Pregnant Women Attending Public Health Facilities in Hossana town, South Ethiopia [Internet]. 2019 [cited 2024 Mar 6]. Available from: https://www.researchsquare.com

62. Shaun MMA, Nizum MWR, Shuvo MA, Fayeza F, Faruk MO, Alam MF, et al. Determinants of minimum dietary diversity of lactating mothers in rural northern region of Bangladesh: A community-based cross-sectional study. Heliyon [Internet]. 2023 Jan 1 [cited 2024 Mar 7];9(1). Available from: https://www.cell.com/heliyon/abstract/S2405-8440(22)04064-6

63. Zeisel SH, da Costa KA. Choline: An Essential Nutrient for Public Health. Nutr Rev. 2009 Nov;67(11):615–23.

64. Mills JL, Simpson JL, Cunningham GC, Conley MR, Rhoads GG. Vitamin A and birth defects. Am J Obstet Gynecol. 1997 Jul 1;177(1):31–6.

65. Jang W, Kim H, Lee BE, Chang N. Maternal fruit and vegetable or vitamin C consumption during pregnancy is associated with fetal growth and infant growth up to 6 months: results from the Korean Mothers and Children’s Environmental Health (MOCEH) cohort study. Nutr J. 2018 Nov 12;17:105.

66. Campbell RK, Talegawkar SA, Christian P, LeClerq SC, Khatry SK, Wu LSF, et al. Seasonal Dietary Intakes and Socioeconomic Status among Women in the Terai of Nepal. J Health Popul Nutr. 2014 Jun;32(2):198.

67. Rathu Manannalage KML, Chai A, Ratnasiri S. Eating to live or living to eat? Exploring the link between calorie satiation, Bennett’s law, and the evolution of food preferences. J Evol Econ. 2023 Sep 1;33(4):1197–236.

68. Harris-Fry H, Shrestha N, Costello A, Saville NM. Determinants of intra-household food allocation between adults in South Asia – a systematic review. Int J Equity Health. 2017 Jun 21;16:107.

69. Kang Y, Hurley KM, Ruel-Bergeron J, Monclus AB, Oemcke R, Wu LSF, et al. Household food insecurity is associated with low dietary diversity among pregnant and lactating women in rural Malawi. Public Health Nutr. 2019 Mar;22(4):697–705.

